# From disease liability to diagnosis liability: an expanded view of electronic health record genetics

**DOI:** 10.64898/2026.12.28.26371650

**Authors:** Yazheng Di, Na Cai

**Author notes:** Corresponding authors: Correspondence (Y.D.) and (N.C.).

## Abstract

Electronic health record (EHR)-linked biobanks reveal pervasive cross-disease genetic overlap, commonly attributed to shared disease mechanisms. Diagnoses also depend on healthcare engagement, and how much this affects the genetics of diagnoses has not been quantified. For example, a policy change in dementia diagnosis lowered the Alzheimer’s disease polygenic risk scores of newly diagnosed patients. We therefore propose a diagnosis liability threshold model, in which diagnoses depend on both disease liability and heritable healthcare engagement, with their relative contributions set by disease–diagnosis alignment. Contrasting EHR diagnoses and non-EHR measures of multiple diseases, we identify an EHR method factor capturing healthcare engagement, and use it to separate healthcare engagement from shared disease liability in cross-disease common factors. Genetic sharing with this factor varies across diseases, tracks independent proxies of disease–diagnosis alignment and is conserved across FinnGen, the Million Veteran Program and BioBank Japan. Body mass index and educational attainment show apparent causal effects on both healthcare engagement and shared disease liability, but only genetic sharing with the latter follows their causal effects across disease outcomes. The brain enrichment of a cross-disease common factor, often read as shared neurobiology, thus conflates these risk-factor pathways with a healthcare-engagement component enriched in dorsal spinal cord neurons likely relaying somatosensory and interoceptive signals. Our framework enables their separation and characterization.

## Introduction

The increasing availability of biobanks that link genetic data to electronic health records (EHRs) has transformed human genetics by enabling systematic scans across thousands of diagnoses simultaneously^1^. Dissecting the genetic overlap among these diagnoses may reshape our understanding of cross-disease relationships, guiding efforts to explain multimorbidity, identify pleiotropic loci, prioritise drug targets and refine disease classification^1,2^. A growing number of multivariate and latent-variable methods have been developed and have driven substantial discovery^3–7^. However, determining the extent to which a factor extracted from genetic covariance reflects shared disease aetiology rather than shared ascertainment processes remains unresolved^1,8,9^.

In EHRs, a diagnosis is recorded only when a person seeks care, reports symptoms and is clinically evaluated, so ascertainment depends on healthcare engagement, itself a heritable trait^10^. A standard common factor estimated from EHR diagnoses across diseases, such as the 21-disease common factor (*CF21*)^5^, does not distinguish shared healthcare engagement from shared disease aetiology. This is akin to latent factors in gene-expression studies, which capture both shared regulation by master transcription factors and large expression shifts due to technical confounders^11,12^. Crucially, unlike random noise, unmodelled heritable healthcare-engagement effects do not average out as EHR-linked biobanks expand, and can increasingly shape cross-disease covariance^13–15^. While such biases have been well documented in epidemiological studies^16–19^, and indirect evidence has shown that they are also in genetic studies^20–22^, direct tests and quantification of how much healthcare engagement contributes to each diagnosis remain unclear. Equally unclear is whether cross-diagnosis factors reflect healthcare engagement alone or also retain shared disease aetiology, and which socioeconomic, behavioural or other processes underlie healthcare engagement itself^23–25^. An explicit framework to quantify and separate these contributions is therefore needed.

Here we introduce an extension to the liability threshold model of disease^26^, the *diagnosis liability threshold model*. In this model, an individual’s liability to receiving a diagnosis combines their disease liability with their propensity to engage with healthcare, and the relative contribution of the two depends on how closely the diagnosis aligns with the disease (disease–diagnosis alignment; **Fig. 1a,g**). Consistent with this model, changes in UK diagnostic policy for dementia were followed by immediate shifts in the polygenic risk scores (PRS) of newly diagnosed cases. We then use a multi-trait multi-method (MTMM) framework^15,27^ to isolate a healthcare-engagement factor, the EHR method factor, by contrasting diagnoses with non-EHR measures of disease in the UK Biobank (UKB)^28^. Across more than 200 genome-wide association studies (GWAS) spanning 81 diseases from UKB^28^, FinnGen^29^, the Million Veteran Program (MVP)^30^, and BioBank Japan (BBJ)^31^, genetic sharing with the EHR method factor tracks independent proxies of disease–diagnosis alignment, as the model predicts, and is highly consistent across biobanks and ancestries. Importantly, this enables us to further dissect what remains of a standard common factor once healthcare engagement is partitioned out, and to show that it retains genuine shared aetiology. Lastly, we identify genetic effects enriched in dorsal spinal cord neurons, which relay somatosensory and interoceptive signals, as a potential contributor to healthcare engagement.

**Figure 1.**
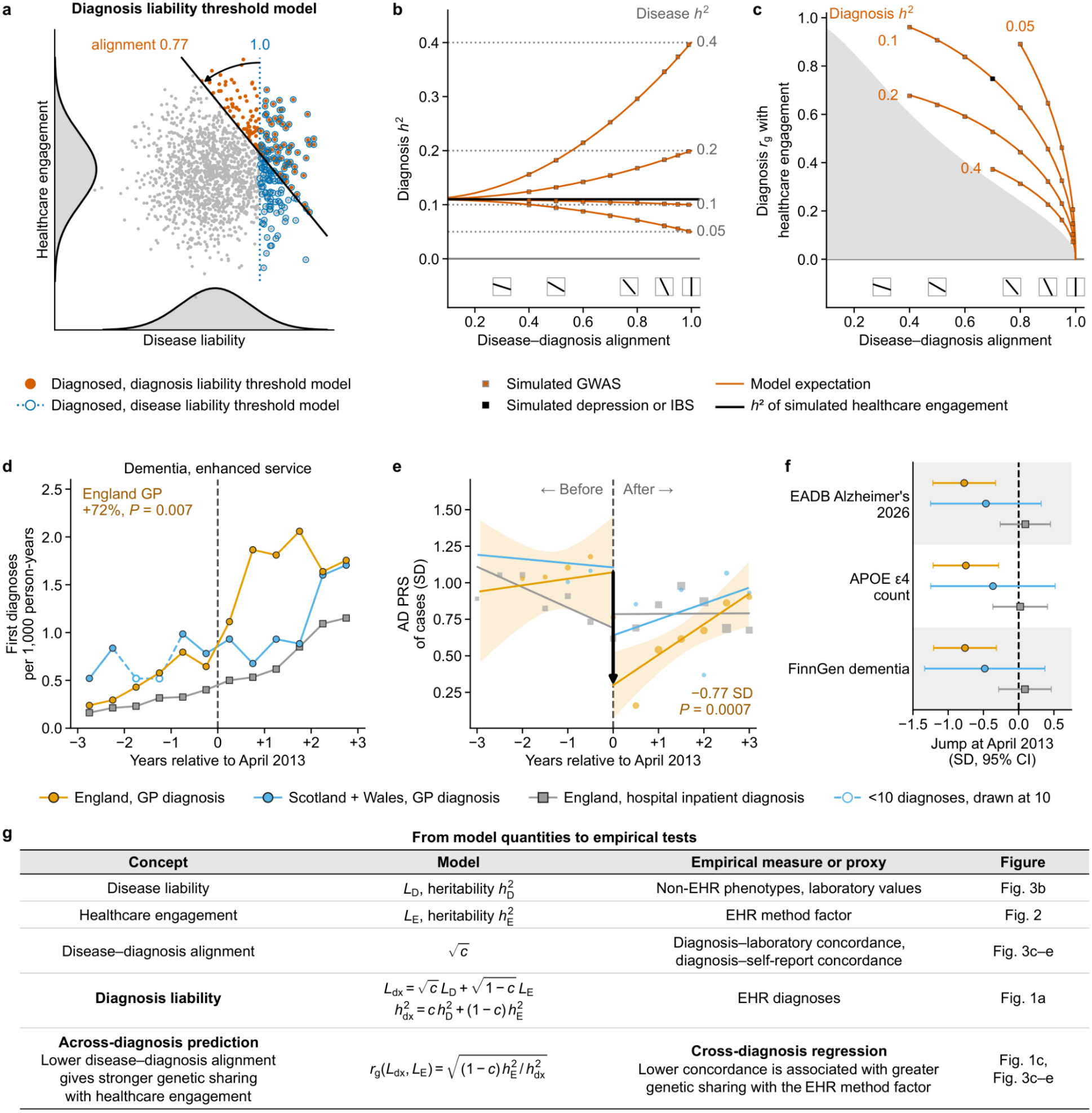
Diagnosis liability threshold model and quasi-experimental evidence from dementia. **a**, Left, schematic comparing the *disease liability threshold model* (blue, alignment = 1.0) and the *diagnosis liability threshold model* (black line, alignment = 0.77; filled orange circles) across disease liability and healthcare engagement. Lower disease–diagnosis alignment tilts the black threshold line away from vertical, selecting diagnosed cases with lower disease liability and higher healthcare engagement (filled orange circles). **b**, Simulated diagnosis heritability (*h*^2^) against disease–diagnosis alignment across levels of disease *h*^2^ (grey dotted lines); the solid black line marks simulated healthcare-engagement *h*^2^ = 0.11, and insets along the x axis show the orientation of the black threshold line in **a**. **c**, *r*_g_ between simulated EHR diagnosis GWAS and healthcare engagement against disease–diagnosis alignment. Grey area indicates combinations not possible under the model, because they would require a disease h^2^ above 0.90. IBS: irritable bowel syndrome. **d-f.** Dementia diagnosis rates surge and Alzheimer’s disease polygenic risk scores drop after a primary-care case-finding incentive. **d**, First-diagnosis rate of dementia (per 1,000 person-years, 6-month bins) within ±3 years of the April 2013 England Dementia Directed Enhanced Service across England general practitioner (GP), Scotland and Wales GP, and England hospital inpatient diagnoses. Inset reports the local-linear relative jump and two-sided P value for England GP diagnoses. England hospital inpatient diagnoses (incidence −6%, P = 0.61) and Scotland and Wales GP diagnoses (incidence −21%, P = 0.35) showed no significant discontinuity in diagnosis rate. **e**, Mean Alzheimer’s disease (AD) polygenic risk score (PRS, in SD) of newly diagnosed dementia cases across 6-month bins; lines show segmented linear fits adjusted for age, age^2^, and sex; the shaded band shows the 95% CI for England GP diagnoses; point size is proportional to bin case count; the vertical arrow and inset show the estimated England GP discontinuity and two-sided P value. **f,** Estimated PRS discontinuity at April 2013 (SD, 95% CI) across three AD genetic scores. **g,** Components of the diagnosis liability threshold model, their empirical measures or proxies and the figures in which each is tested (definitions and derivations in **Methods**). The relation between alignment and genetic sharing is read at fixed diagnosis and healthcare-engagement heritability, corresponding to the separate curves in **c**.

Altogether, our results reveal that a diagnosis reflects not only how disease arises but also how it comes to clinical attention, and provides a framework to disentangle the two.

## Results

### Diagnosis liability threshold model

We propose a *diagnosis liability threshold model* (**Fig. 1a,g**). In this model, we distinguish between one’s *liability* to a disease and one’s *diagnosis* of the same disease in the healthcare system. Whether one receives a diagnosis depends not only on *disease liability*, but also on *healthcare engagement*, a trait that is heritable and affects many diseases. Like disease liability, healthcare engagement likely has biological underpinnings, and the two differ not in kind but in what they act on: disease liability affects whether disease develops, whereas healthcare engagement affects whether it is recognised and recorded. How reliably a disease prompts a diagnosis varies across diseases, depending on the nature of the disease and healthcare policies. For example, a condition that reliably prompts medical attention (such as cancer), or a diagnosis with routine clinical screening (such as hypertension) could have little contribution from healthcare engagement, while other conditions (such as pain, depression) rely much more on patients seeking care and reporting symptoms to be diagnosed. We describe this as *disease-diagnosis alignment* (**Methods**), which we hypothesise shapes the genetic sharing (in terms of genetic correlation, *r*_g_) between diagnosis and healthcare engagement.

To quantify this effect, we simulate diagnosis GWAS combining disease liability with an orthogonal, heritable healthcare-engagement axis across a range of disease heritabilities (*h*^2^) and alignments (**Fig. 1a, Methods, Supplementary Methods**). Simulation results closely match mathematical expectations: as alignment drops, diagnosis *h*^2^ is pulled away from disease *h*^2^ toward that of healthcare engagement (**Fig. 1b**), while genetic sharing with healthcare engagement rises sharply (**Fig. 1c**). In the worst-case scenario, a modestly heritable disease that has low disease-diagnosis alignment (*alignment* = 0.70, disease *h*^2^ = 0.10, diagnosis *h*^2^ = 0.11; values comparable to that of depression or irritable bowel syndrome diagnoses) would have more than half of its diagnostic *h*^2^ (53%) arising from healthcare engagement (*r*_g_ = 0.73, **Fig. 1c**), despite having no shared causal genetic effects between disease and the healthcare engagement.

We first ask, within a single disease, whether a change in diagnostic practice alone can shift who gets diagnosed (orange filled circles in **Fig. 1a**). The England Dementia Directed Enhanced Service, launched in April 2013, incentivised general practitioners (GPs) to assess at-risk patients for dementia during routine visits^32^. We use an interrupted time series design to compare people newly diagnosed before and after its launch (**Methods, Supplementary Methods**). Immediately after launch, the rate of first dementia diagnoses in England GP records rose by 72% (P = 0.0074; **Fig. 1d**), and the Alzheimer’s disease PRS^33^ of newly diagnosed patients dropped by 0.77 SD (P = 0.0007; **Fig. 1e,f; Supplementary Tables 1 and 2; Methods**). In contrast, patient groups not targeted by the policy change, including England hospital inpatient diagnoses and Scotland and Wales GP diagnoses, show no significant discontinuity in either diagnosis rate or PRS (**Fig. 1d-f**). For depression, the introduction (April 2006) and retirement (April 2013) of UK Quality and Outcomes Framework (QOF) case-finding indicators were followed by weaker shifts in the expected directions (**Extended Data Fig. 1**, **Supplementary Note 1**). Together, these quasi-experimental results are consistent with our model, showing that changing how a condition is diagnosed can draw in lower-liability cases and alter the genetic composition of newly diagnosed patients.

**Extended Data Figure 1.**
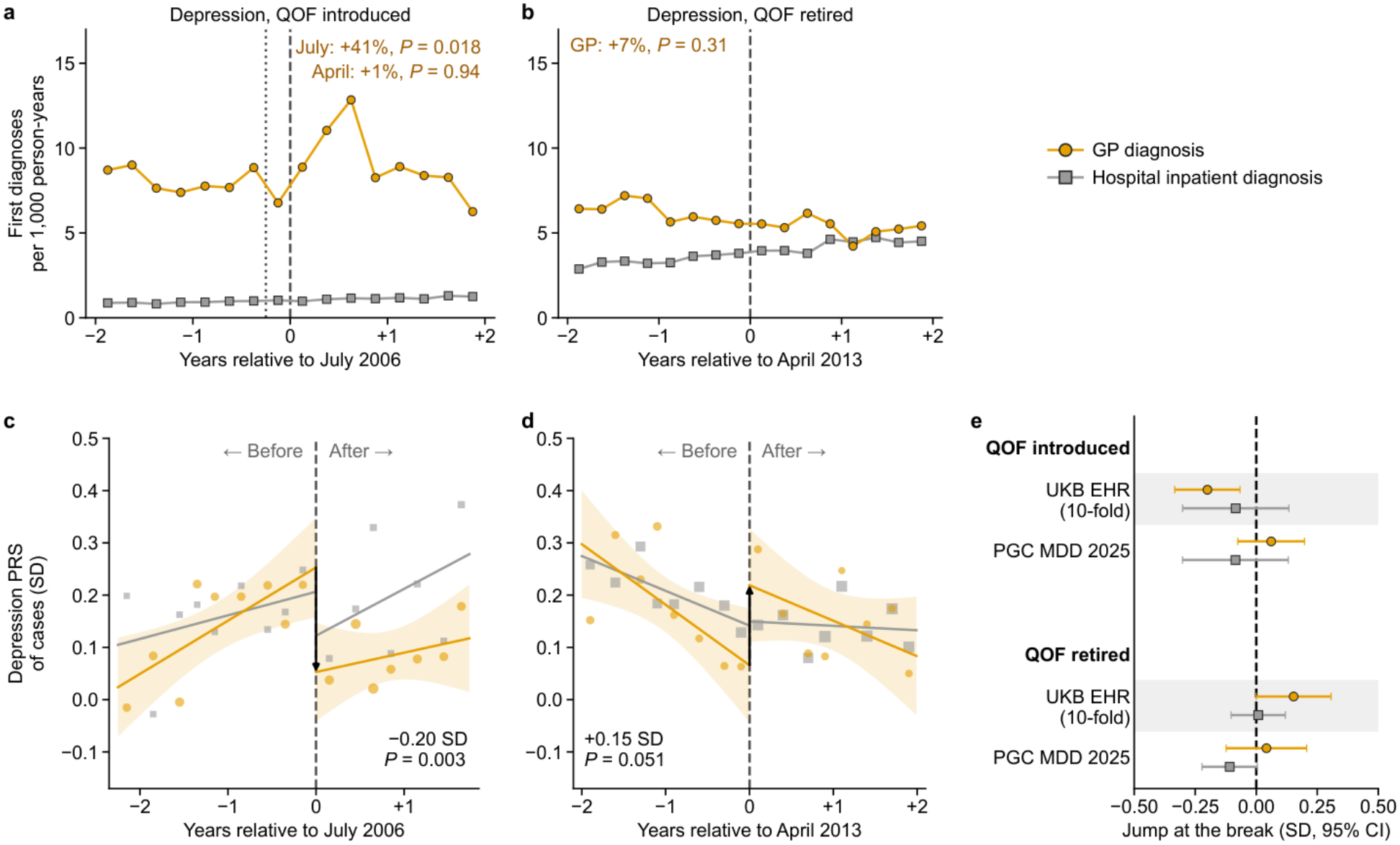
Depression diagnosis rates and polygenic risk scores across introduction and retirement of UK Quality and Outcomes Framework (QOF) indicators. **a,b**, Quarterly first-diagnosis rate of depression (per 1,000 person-years) within ±2 years of the April 2006 QOF introduction (plotted relative to the July 2006 incidence break; dotted vertical line marks April 2006; **a**) and April 2013 QOF retirement (**b**), comparing UK general practitioner (GP) against hospital inpatient diagnoses; insets report local-linear relative jumps and two-sided *P* values. **c,d**, Mean UK Biobank (UKB) electronic health record (EHR) depression polygenic risk score (PRS, in SD) of newly diagnosed depression cases across 3-month bins at the July 2006 incidence break (**c**) and April 2013 retirement (**d**). Lines show segmented linear fits adjusted for age, age^2^, and sex; shaded bands show 95% CIs for GP diagnoses; point size is proportional to bin case count; vertical arrows and insets show estimated GP discontinuities and two-sided *P* values. **e**, Estimated PRS discontinuity (SD, 95% CI) at both dates for the UKB EHR depression PRS (10-fold cross-validated within UKB) and a UKB-independent (PGC MDD 2025^34^) PRS.

### Isolating the EHR method factor using the multi-trait multi-method factor model

We next aim to test whether, across diseases, disease–diagnosis alignment affects genetic sharing between diagnosis and healthcare engagement. To do this, we need to empirically estimate the genetic effects of healthcare engagement and disease–diagnosis alignment.

We therefore propose the use of an MTMM framework (**Methods**)^15,27^, which leverages disease phenotypes ascertained independently of EHR diagnoses. MTMM assumes each ascertainment method brings a specific method effect, and by cross-referencing GWAS from EHR diagnosis and non-EHR disease phenotypes, we can extract an EHR method factor that captures healthcare engagement (**Fig. 2a**), separating it from shared disease aetiology or other sources of bias. This differs from common practice^3–5^, where one (or more) common factor is extracted to explain all genetic sharing across diagnoses (**Fig. 2a**), resulting in conflation between healthcare engagement effects and bona fide shared aetiology across diseases.

**Figure 2.**
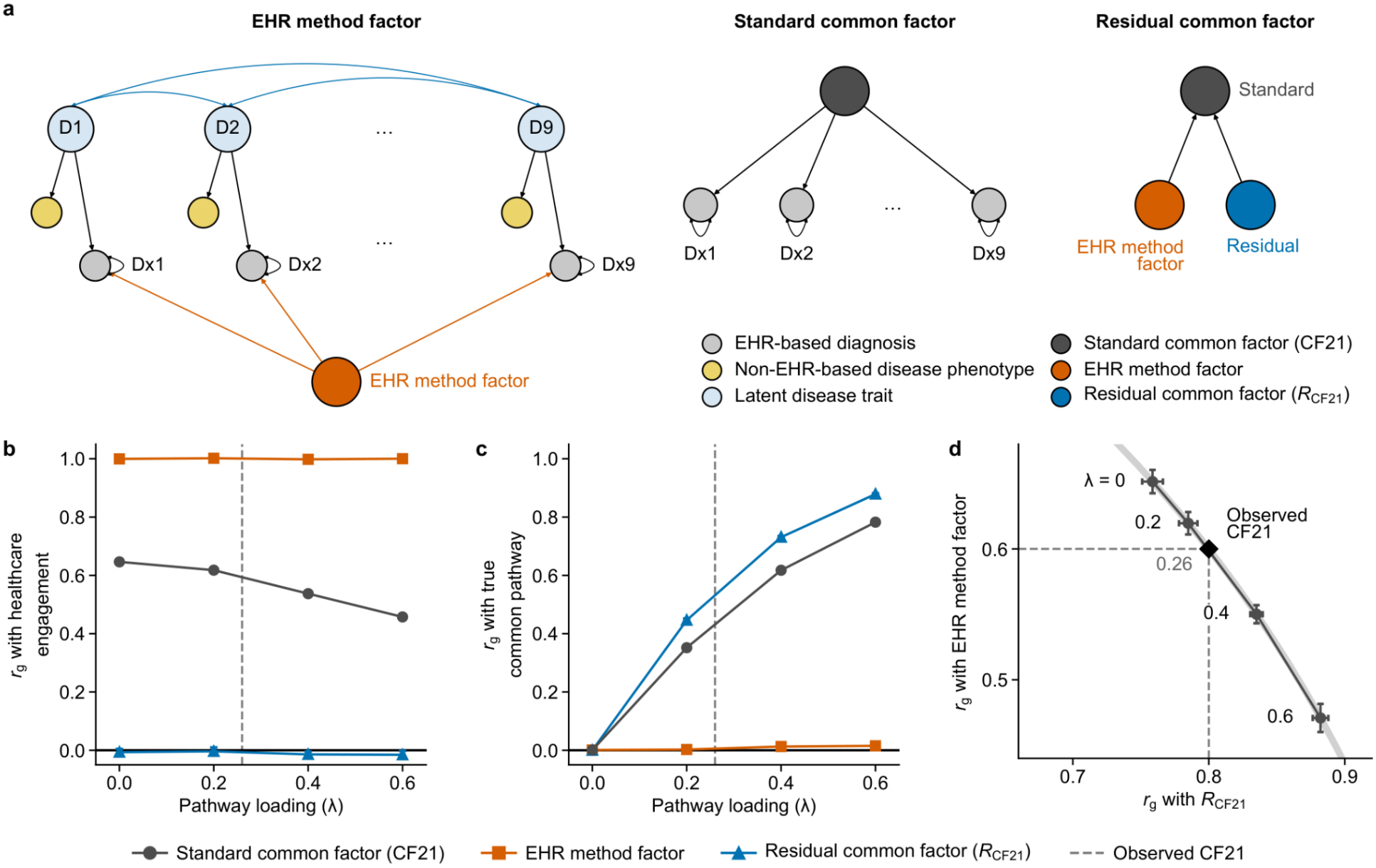
EHR method factor disentangles healthcare engagement from the true common pathway. **a,** Path diagrams of the *EHR method factor* anchored by non-EHR reference phenotypes and the orthogonal *residual common factor* obtained by residualising the standard common factor on the EHR method factor. **b, c,** Multi-disease simulation evaluating *r*_g_ of the standard common factor, the EHR method factor, and the residual common factor with healthcare engagement (**b**), and true common pathway (**c**) across pathway loadings (λ). The loading of healthcare engagement was fixed at 0.33. **d**, Simulated *r*_g_ of the standard common factor with the EHR method factor against its *r*_g_ with the residual common factor, one point per λ. The black diamond marks the observed *r*_g_ of CF21 with the EHR method factor and with *R*_CF21_.

To test this model, we simulate a setting where both healthcare engagement and a cross-disease common pathway factor load onto six disease diagnoses, varying the loading of the latter onto each disease (λ ∈ {0, 0.2, 0.4, 0.6}; **Methods, Supplementary Methods**). We find that the MTMM model consistently identifies healthcare engagement as an EHR method factor, distinguishing it from the common pathway factor (**Fig. 2b,c**). By contrast, a standard common factor model would conflate the common pathway with healthcare engagement. As λ, how much the cross-disease common pathway contributes to each disease, rises from 0 to 0.6, the standard common factor’s genetic sharing falls from 0.65 to 0.47 with the EHR method factor and rises from 0.76 to 0.88 with the residual factor (**Fig. 2d**). What this means is the MTMM model enables us to regress healthcare engagement, captured by the EHR method factor, out of the standard common factor (using GWAS-by-subtraction^35^, **Methods**) to obtain a residual factor (**Fig. 2a**) that reflects the common pathway more specifically than the standard common factor (**Fig. 2c**).

Finally, we apply MTMM to real data in UKB (nine diagnoses with non-EHR phenotypes^21^, **Methods**) and derive an empirical EHR method factor (**Supplementary Fig. 1a**). We then residualise the published 21-diagnosis *transdiagnostic physical-illness factor* (CF21)^5^ on it, giving an orthogonal *residual factor* (*R_CF21_*; **Supplementary Fig. 1b**; **Supplementary Note 2**). *CF21*, which can be seen as a standard common factor, has *r*_g_ = 0.60 with our empirical EHR method factor and *r*_g_ = 0.80 with *R*_CF21_ (**Fig. 2d**). These values lie closest to the λ = 0.26 simulation (**Fig. 2d**), where the common pathway accounts for only 7% of each disease’s genetic variance. In other words, more of what a cross-disease factor shares across EHR diagnoses may reflect how disease comes to clinical attention than how it arises.

### Validating the EHR method factor using per-disease genetic sharing

Importantly, the MTMM framework does not assume that the EHR method factor is driven by healthcare engagement or any other specific mechanism. Downstream characterisation of the empirical EHR method factor is therefore necessary. In the first instance, we quantify each diagnosis’s genetic sharing along the two orthogonal axes identified by the EHR method factor (*r*_g,EHR_) and *R*_CF21_ (*r*_g,*R*CF21_). We first assess 58 somatic diagnoses in FinnGen for their genetic sharing with the EHR method factor (**Fig. 3a**; **Supplementary Table 3, Methods**). The 10 highest-ranking diagnoses (0.40–0.57) are predominantly functional conditions from musculoskeletal (chapter M in the ICD-10 coding system) and digestive (chapter K) codes. By contrast, the 10 lowest-ranking diagnoses cluster near zero and comprise neoplastic, endocrine, and other objectively ascertained conditions. This is consistent with our expectation that *r*_g,EHR_ reflects variation in disease–diagnosis alignment across diseases.

**Figure 3.**
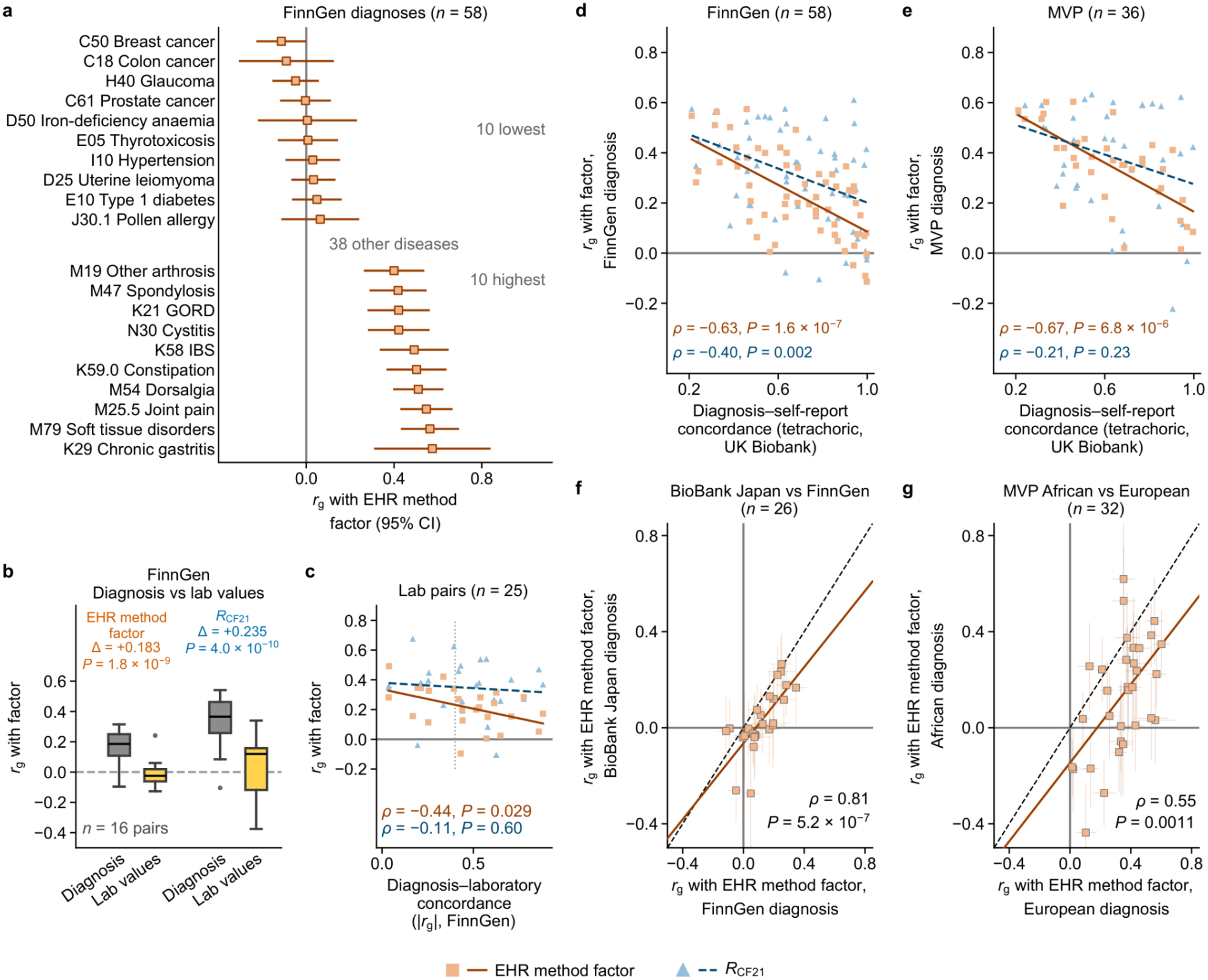
Disease–diagnosis alignment ranks EHR-method genetic sharing across biobanks and ancestries. **a**, Genetic correlation (*r*_g_, 95% CI) with the EHR method factor across 58 FinnGen diagnoses, showing the 10 highest- and 10 lowest-ranking diagnoses (full results in **Supplementary Table 3**). **b**, Paired comparison of *r*_g_ with EHR method factor and the residual common factor (*R*_CF21_) between FinnGen EHR diagnoses and their matched laboratory values across 16 genetically aligned pairs (|*r*_g_| ≥ 0.4); Δ is the random-effects pooled difference (diagnosis − laboratory value) across pairs, each with a block-jackknife standard error (200 blocks). **c**, *r*_g_ with EHR method factor and *R*_CF21_ against diagnosis–laboratory concordance (|*r*_g_| between each FinnGen diagnosis and its matched laboratory value; *n* = 25). The dotted vertical line marks |*r*_g_| = 0.4. **d,e**, *r*_g_ with EHR method factor and *R*_CF21_ against UK Biobank diagnosis–self-report concordance (tetrachoric correlation) in FinnGen (*n* = 58; **d**) and the Million Veteran Program (MVP; *n* = 36; **e**). **f**, *r*_g_ with EHR method factor in BioBank Japan versus FinnGen across 26 matched diagnoses. **g,** *r*_g_ with EHR method factor in the MVP HARE African ancestry group versus European ancestry across 32 diagnoses; crosshairs show standard errors and the dashed line denotes *y* = *x*. In **c–g**, lines show linear fits and inset values show Spearman ρ; all *P* values are two-sided.

We also expect EHR-method genetic sharing to drop substantially when a diagnosis is replaced with an objective, non-diagnostic proxy of disease liability. To test this, we compare *r*_g,EHR_ between individual diagnoses and their matched disease-relevant laboratory values (**Methods**). Across 16 laboratory–diagnosis pairs, *r*_g,EHR_ averages −0.01 on laboratory values and is significantly higher on the corresponding diagnoses (average *r*_g_ = 0.16, *P* = 1.8 × 10^−9^; **Fig. 3b**; **Supplementary Fig. 2a**; **Supplementary Table 4**). This difference is unlikely due to informed presence^18^ or selection bias^19^ in the FinnGen laboratory values, as we find no evidence of it in the similarly ascertained UK Biobank GP laboratory values^36^ (**Supplementary Fig. 2b–c**; **Supplementary Note 3**; **Supplementary Table 4**). Overall, these results are consistent with *r*_g,EHR_ arising from diagnostic recording rather than underlying disease liability.

We then compare *r*_g,*R*CF21_ between FinnGen diagnoses and Kanta laboratory values across the same 16 laboratory–diagnosis pairs (**Fig. 3b, Supplementary Methods**). *r*_g,*R*CF21_ is positive for several metabolic and disease-relevant laboratory values (average *r*_g_ = 0.06; **Supplementary Fig. 2a**), and, unexpectedly, it is also significantly higher for diagnoses than for laboratory values (**Fig. 3b**). This may reflect two non-exclusive explanations: individual laboratory values are specific yet insufficient proxies for full disease liability (missing shared disease aetiology reflected in *R*_CF21_), and *R*_CF21_ may contain residual diagnosis liability contributions not captured by the EHR method factor.

### Genetic sharing with the EHR method factor reflects disease–diagnosis alignment across diseases and cohorts

The EHR method factor behaves as expected, which enables us to test our hypothesis across diseases: diagnoses with lower disease–diagnosis alignment should exhibit stronger genetic sharing with healthcare engagement (**Fig. 1a,g**). To do this, we use |*r*_g_| between diagnoses and their matched laboratory values (diagnosis–laboratory concordance) as a first empirical proxy for disease–diagnosis alignment, based on the assumption that laboratory values are proxies of disease liability (**Fig. 1a,g**). As expected, we find that diagnosis–laboratory concordance is negatively correlated with the diagnoses’ *r*_g,EHR_ (ρ = −0.44, *P* = 0.029, **Fig. 3c**), with no clear relationship with *r*_g,*R*CF21_ (ρ = −0.11, *P* = 0.60, **Fig. 3c**). To extend this test to diseases without relevant laboratory values available for analysis, we use a second empirical proxy for disease–diagnosis alignment, the tetrachoric correlation between EHR diagnosis and self-report in UKB (diagnosis–self-report concordance, **Methods**, **Supplementary Note 4**). Despite differences in healthcare policies across nations, UKB diagnosis–self-report concordance strongly predicts *r*_g,EHR_ across diagnoses in two independent EHRs, FinnGen (ρ = −0.63, *P* = 1.6 × 10⁻⁷; **Fig. 3d**) and the MVP (ρ = −0.67, *P* = 6.8 × 10⁻⁶; **Fig. 3e**), and, as expected, is less strongly predictive of *r*_g,*R*CF21_ (**Fig. 3d–e**). The same pattern extends to psychiatric disorder GWAS from the Psychiatric Genomics Consortium (PGC), with EHR-based GWAS showing substantially higher EHR-method genetic sharing than non-EHR GWAS of the same disorders (**Extended Data Fig. 2a–b**; **Supplementary Note 5**; **Supplementary Table 3**).

Finally, we look across ancestries: across 26 matched diagnoses with released GWAS summary statistics in BBJ (**Methods**) and FinnGen, UKB diagnosis–self-report concordance spans too narrow a range to perform the regression above (even in FinnGen, the concordance association is no longer significant when restricted to these 26 diseases; **Supplementary Note 6** and **Supplementary Fig. 6**). Instead, we compare *r*_g,EHR_ across FinnGen and BBJ directly and find that they are strongly correlated (ρ = 0.81, *P* = 5.2 × 10^−7^, **Fig. 3f**). The ranking is also conserved in the MVP HARE African ancestry group (**Methods**), whose genetic correlations with the EHR method factor across 32 diagnoses track those of MVP European ancestry (ρ = 0.55, *P* = 0.0011, **Fig. 3g; Supplementary Note 6**). Together, these analyses not only validate our hypothesis, but also demonstrate its generalisability. The replication of diagnoses’ *r*_g,EHR_ across cohorts and ancestries shows that EHR-method effects are not local healthcare noise, but reflect a generalisable, heritable trait that captures how one engages with healthcare to obtain disease diagnoses.

**Extended Data Figure 2.**
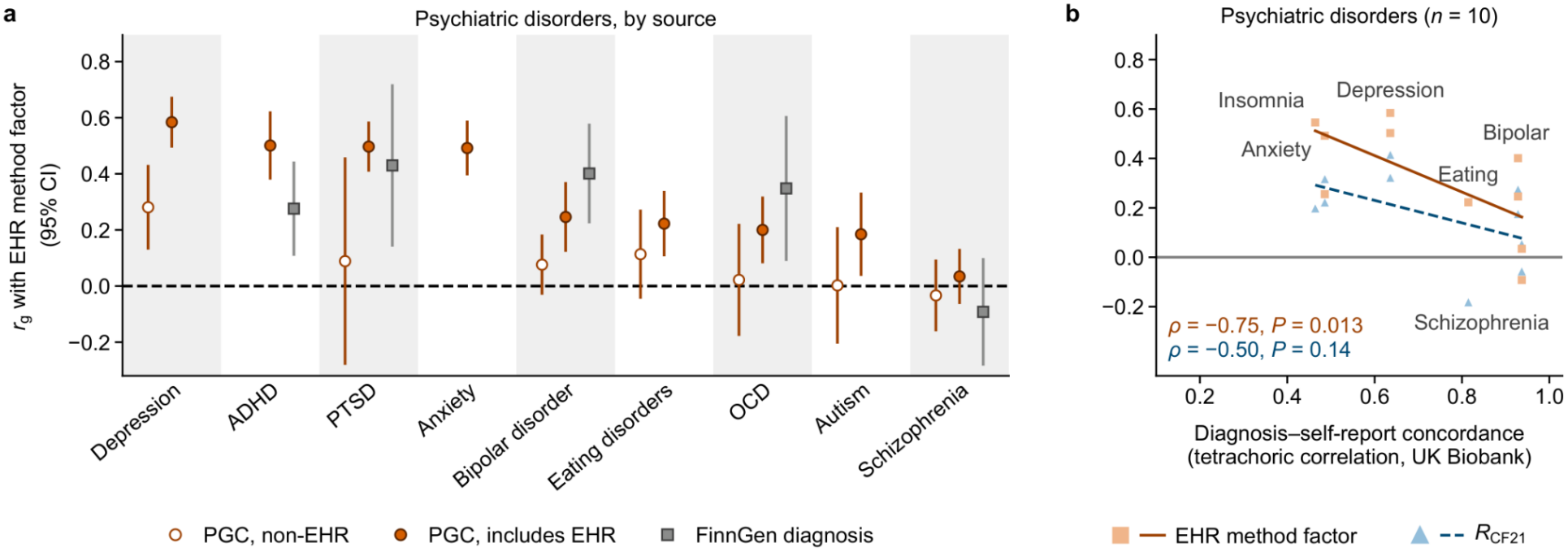
Disease–diagnosis alignment ranks EHR-method genetic sharing across psychiatric disorders. **a**, *r*_g_ with EHR method factor (95% CI) across nine psychiatric disorders stratified by ascertainment source: non-EHR Psychiatric Genomics Consortium (PGC) GWAS, PGC meta-analyses including EHR cohorts, and FinnGen EHR diagnoses. **b**, *r*_g_ with EHR method factor and *R*_CF21_ against UK Biobank diagnosis–self-report concordance across 10 EHR-based psychiatric GWAS spanning six conditions. Lines show linear fits and inset values show Spearman ρ; all *P* values are two-sided.

### Genetic sharing with the residual common factor reflects shared disease aetiology and unexplained diagnosis-specific covariance

In our simulation, the residual factor recovers bona fide shared aetiology (**Fig. 2c**). In practice, *R*_CF21_ also retains diagnosis-specific covariance: its genetic sharing is inflated on diagnoses relative to matched laboratory values (**Fig. 3b**), and across diagnoses its genetic sharing tracks that of the EHR method factor, though with lower statistical significance (**Fig. 3d**). We therefore ask which part of *R*_CF21_ reflects shared disease aetiology.

Because body mass index (BMI) and educational attainment (EA) are widely reported as causal risk factors across diseases^37,38^, and their direct genetic effects from family-based GWAS^39^ correlate more strongly with *R*_CF21_ than with the EHR method factor (**Extended Data Fig. 3a, Supplementary Note 7**), we expect them to be causally associated with *R_CF21_*, not the EHR method factor. However, Mendelian randomisation (MR, **Methods, Supplementary Note 8**) shows significant effects of BMI and EA on both factors (*R*_CF21_: BMI β = 0.26, SE = 0.035, *P* = 1.2 × 10^−13^, EA β = −0.36, SE = 0.041, *P* = 1.1 × 10^−18^; EHR method factor: BMI β = 0.36, SE = 0.086, *P* = 3.1 × 10^−5^, EA β = −0.55, SE = 0.103, *P* = 1.2 × 10^−7^, **Supplementary Table 5**), meaning a direct MR test using BMI and EA as exposures cannot distinguish between them.

We therefore use a cross-outcome regression framework to analyse how BMI and EA effects act through the two factors across disease outcomes (such as diagnoses and disease-relevant laboratory values, as in **Fig. 3c–e**). We reason that if a factor genuinely reflects BMI- or EA-mediated biology, outcomes more strongly affected by BMI or EA should show stronger genetic sharing with that factor, whereas unaffected outcomes should show none. Across laboratory values, *r*_g,*R*CF21_ correlate with the MR effects of BMI (ρ = 0.78, *P* = 0.0011; **Fig. 4a**) and EA (ρ = −0.71, *P* = 0.0048; **Fig. 4b**), with the intercepts near zero at zero MR effect (**Fig. 4a,b**). Thus, *r*_g,*R*CF21_ across laboratory values is largely explained by the causal effects of BMI and EA, with unaffected laboratory values showing essentially no genetic sharing with *R*_CF21_. In other words, *R*_CF21_ indexes a genuine BMI- and EA-mediated pathway acting across disease-related laboratory values.

**Figure 4.**
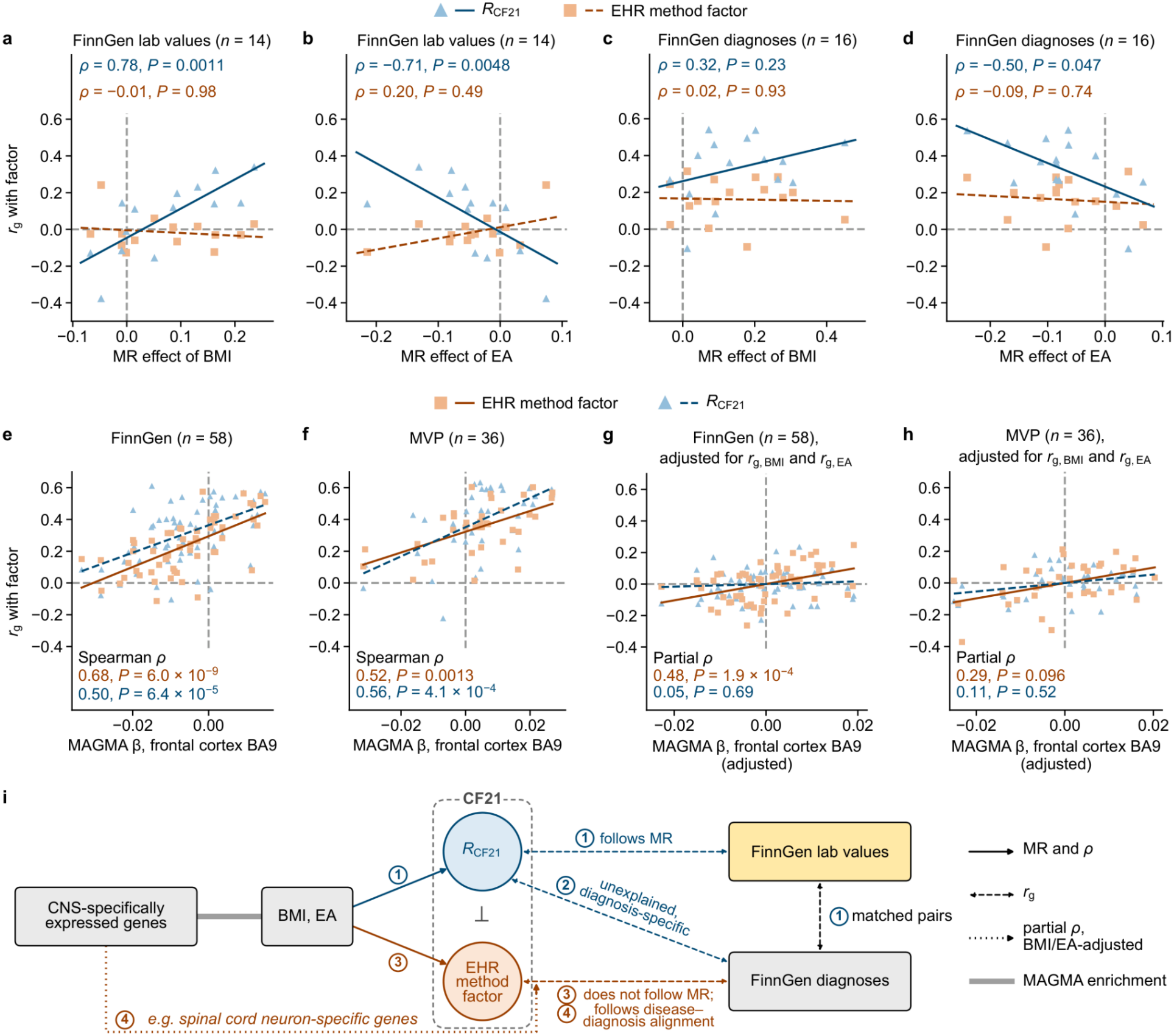
Distinguishing EHR method factor from the residual common factor through cross-outcome regression on Mendelian randomisation effects and MAGMA brain tissue enrichment. **a–d,** Cross-outcome regressions of *r*_g_ with *R*_CF21_ and EHR method factor against BMI (**a,c**) and EA (**b,d**) MR effects across matched laboratory values (*n* = 14 unique markers; **a,b**) and FinnGen diagnoses (*n* = 16; **c,d**). Lines show linear fits; inset values show Spearman ρ and two-sided *P* values. **e-h,** Conditioning on *r*_g,BMI_ and *r*_g,EA_ (educational attainment) separates EHR-method genetic sharing from residual genetic sharing across brain tissues. **e,f**, Unadjusted relationship between disease-level MAGMA enrichment (β) in frontal cortex BA9 and *r*_g_ with the EHR method factor or *R_CF21_* across 58 FinnGen diagnoses (**e**) and 36 MVP diagnoses (**f**). **g,h**, Same relationship after adjusting for *r*_g,BMI_ and *r*_g,EA_ in FinnGen (**g**) and MVP (**h**); points and lines show residuals, and inset statistics report partial Spearman ρ. **i**, Conceptual summary of all cross-outcome regression results as four distinct pathways: (1) Genetic enrichment of CNS-specifically expressed genes acts partly through BMI and EA, which exert MR effects on *R*_CF21_, and predicts *r_g,RCF21_* on laboratory values, leaving (2) a diagnosis-specific variance unexplained. (3) BMI and EA also show MR effects on the EHR method factor, but (4) a BMI- and EA-independent CNS-enrichment component (including spinal cord neuron-specific genes; **Extended Data Fig. 4**) further predicts *r_g,EHR_* of diagnoses. All *P* values are two-sided.

In contrast, across diagnoses, the correlations between *r*_g,*R*CF21_ and MR effects are weaker (**Fig. 4c,d**). Even diagnoses with no BMI or EA MR effect have non-zero *r*_g,*R*CF21_ (positive intercept in Fig. 4c,d). These results indicate that a substantial share of *r*_g,*R*CF21_ across EHR diagnoses is diagnosis-specific and unexplained by BMI or EA MR effects. Consistent with this interpretation, MR effects of BMI and EA on EHR diagnoses are inflated relative to their matched laboratory values (**Extended Data Fig. 3b,c; Supplementary Note 8; Supplementary Table 5**). Finally, the correlations between *r*_g,EHR_ and MR effects on both laboratory values and EHR diagnoses are non-significant (**Fig. 4a–d**), as expected if the EHR method factor does not reflect BMI- or EA-mediated pathways. Altogether, through the cross-outcome regression analyses, we are able to separate the two factors: *R*_CF21_ reflects both BMI and EA causal pathways and diagnosis-specific contributions to diagnosis liability not captured by the EHR method factor.

**Extended Data Figure 3.**
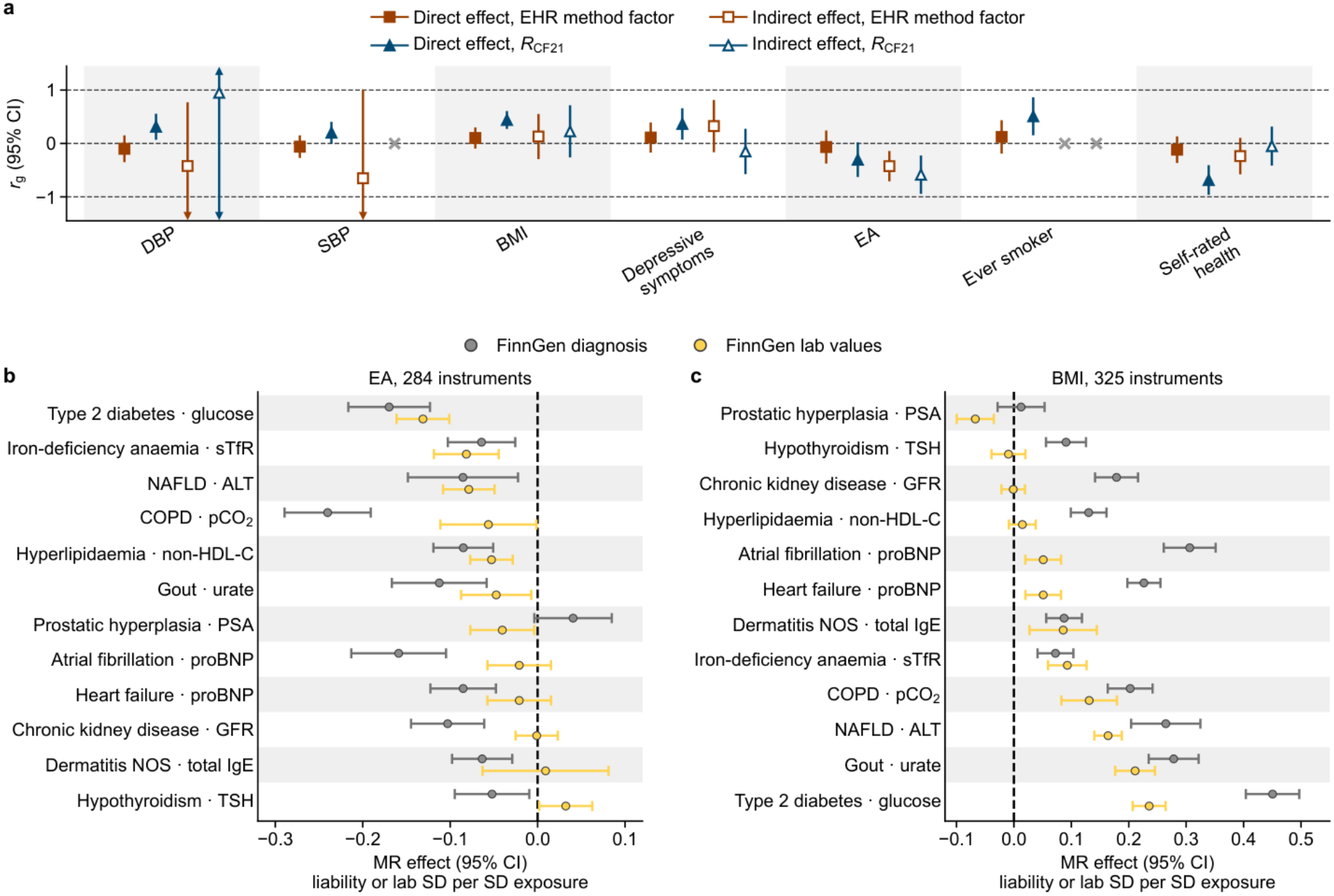
**a**, Genetic correlations (*r*_g_, 95% CI) of direct and indirect genetic effects from family-based GWAS with the EHR method factor and the residual common factor (*R*_CF21_) across seven traits. Arrows denote confidence intervals extending beyond the plotted range; grey crosses indicate non-estimable indirect-effect correlations. DBP, diastolic blood pressure; SBP, systolic blood pressure; BMI, body mass index; EA, educational attainment. **b,c**, Paired two-sample inverse-variance-weighted Mendelian randomisation (MR) effects (95% CI, in liability or laboratory SD per SD exposure) of EA (**b**) and BMI (**c**) on FinnGen EHR diagnoses and their matched laboratory values (12 pairs reaching Bonferroni significance in at least one BMI or EA MR test; full 16 pairs in **Supplementary Table 5**, with laboratory signs aligned to disease risk).

### Genetic sharing with the EHR method factor and residual common factor maps onto distinct central nervous system signals

We next want to know what cell types and tissues EHR method factor and *R*_CF21_ effects are working through. Previous work on cross-disease genetic factors has shown enrichment in brain-specific genes, and this has often been interpreted as evidence for shared neurobiological pathways^4,40–42^. We therefore also want to know if this remains true in light of our findings that CF21 can be decomposed into the EHR method factor, which captures healthcare engagement, and *R*_CF21_, which captures risk-factor effects on disease liabilities. To do this we first perform MAGMA^43^ gene-property analysis on CF21, the EHR method factor and *R*_CF21_ across all 54 tissues in the GTEx v8 dataset (**Methods, Supplementary Note 9**), and find that the *h*^2^ of CF21 is enriched in genes specifically expressed in 11 regions of the brain at FDR < 0.05 (led by frontal cortex BA9, *P* = 9.0 × 10^−5^). The *h*^2^ of the EHR method factor and *R*_CF21_ both show no significant tissue enrichment (0/54 at FDR < 0.05; **Extended Data Fig. 4a**), likely due to a lack of power. Again, a direct MAGMA test fails to distinguish between EHR method factor and *R*_CF21_.

We therefore extend our cross-diagnosis regression framework to further investigate this: if a factor acts through brain-expressed genes, diagnoses with higher brain enrichment should show stronger genetic sharing with that factor. We first estimate MAGMA *h*^2^ enrichment (β) in frontal cortex BA9 for 58 diagnoses in FinnGen and 36 diagnoses in MVP (**Supplementary Table 6**), and then regress their *r*_g,EHR_ and *r*_g,*R*CF21_ on these enrichment estimates. Across diagnoses, BA9 enrichment correlates strongly and positively with both *r*_g,EHR_ and *r*_g,*R*CF21_ (**Fig. 4e,f**). We then add *r*_g,BMI_ and *r*_g,EA_ as two new explanatory variables to the regression model across all diagnoses in both cohorts, since they explain the *r*_g,*R*CF21_ with diagnoses, and are themselves brain-enriched traits^44^. Strikingly, the association between frontal cortex BA9 enrichment and *r*_g,*R*CF21_ drops to near zero in both FinnGen (partial ρ = 0.05, *P* = 0.69; **Fig. 4g**) and MVP diagnoses (partial ρ = 0.11, *P* = 0.52; **Fig. 4h**) after adjusting for *r*_g,BMI_ and *r*_g,EA_. In contrast, *r*_g,EHR_ retains a significant correlation with BA9 enrichment in FinnGen (partial ρ = 0.48, *P* = 1.9 × 10⁻⁴; **Fig. 4g**) and a concordant trend in MVP (partial ρ = 0.29, *P* = 0.096; **Fig. 4h**) after adjusting for *r*_g,BMI_ and *r*_g,EA_. Thus, the brain enrichment captured by *R_CF21_* is largely explained by BMI and EA, whereas the EHR method factor retains a BMI- and EA-independent component.

Lastly, extending this BMI- and EA-adjusted cross-diagnosis regression across 238 tissue and nervous-system cell-type gene sets^45^ (**Methods**) pinpoints mouse spinal cord excitatory neurons as the primary signal for the EHR method factor, discovered in FinnGen and nominally replicated in MVP (**Extended Data Fig. 4b–d**), with no such association for *r*_g,*R*CF21_ (FinnGen *P* = 0.88; MVP *P* = 0.77). This signal persists even upon excluding all pain and musculoskeletal diagnoses (FinnGen n = 44, ρ = 0.36, *P* = 0.018). We then test it in two independent adult human spinal cord atlases^46,47^, which resolve spinal cord neurons into finer dorsal and ventral classes. In both atlases and both biobanks, diagnoses whose heritability is more enriched in dorsal inhibitory neuron-specific genes show stronger *r*_g,EHR_ using continuous specificity (all P ≤ 0.026; **Extended Data Fig. 4e–h**; **Supplementary Note 9**; **Supplementary Table 6**). Together, these results point to dorsal spinal cord neuron-specific genes as a contributor to the EHR method factor.

Together with the cross-outcome regression on MR effects (**Fig. 4a–d**), these results shed light on what lies inside the black box of the cross-diagnosis factors (**Fig. 4i**). Through *R_CF21_*, central nervous system (CNS)-enriched genetic effects act via BMI and EA to explain genetic sharing across outcomes (pathway 1 in **Fig. 4i**), alongside substantial diagnosis-specific covariance that remains unexplained by BMI or EA (pathway 2). Through the EHR method factor, BMI and EA also show MR effects even though cross-diagnosis *r_g,EHR_* tracks disease–diagnosis alignment rather than those MR effects (pathway 3), whereas a BMI- and EA-independent CNS-enrichment component, including dorsal spinal cord neuron-specific genes, predicts *r_g,EHR_* across diagnoses (pathway 4).

**Extended Data Figure 4.**
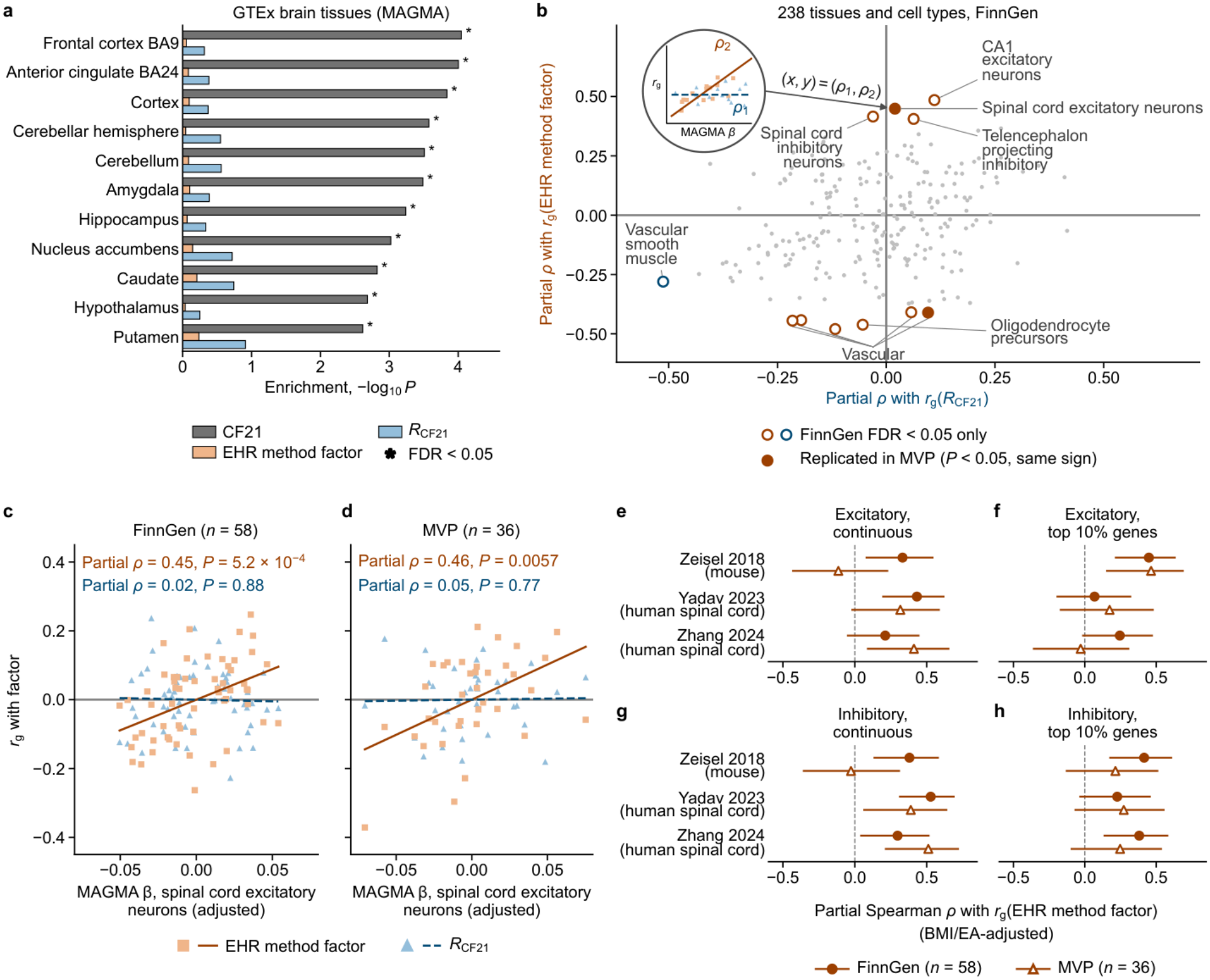
Direct tissue enrichment and BMI- and educational-attainment-independent dorsal spinal cord neuron enrichment. **a**, Direct MAGMA gene-property enrichment (−log10 *P*) of the transdiagnostic physical-illness factor (CF21), EHR method factor, and residual common factor (*R*_CF21_) across the 11 GTEx v8 brain tissues passing false discovery rate (FDR < 0.05) for CF21 out of 54 tissues (asterisks indicate FDR < 0.05; full results in **Supplementary Table 6**). **b**, BMI- and EA-adjusted partial Spearman ρ with *R*_CF21_ versus the EHR method factor across 238 tissue and nervous-system cell-type gene sets (Bryois et al. 2020; 37 GTEx bulk tissues and 201 single-cell types) in FinnGen (open circles, FinnGen FDR < 0.05 only; filled circles, replicated in MVP at *P* < 0.05 with concordant sign; orange, EHR method factor; blue, *R*_CF21_). **c,d**, BMI- and EA-adjusted scatter plots for Zeisel et al. 2018 mouse spinal cord excitatory neurons in FinnGen (*n* = 58; **c**) and MVP (*n* = 36; **d**). **e–h**, Cross-atlas and cross-method partial Spearman ρ (adjusted for *r*_g,BMI_ and *r*_g,EA_; error bars show 95% Fisher-*z* CIs) between spinal cord excitatory (**e,f**) or inhibitory (**g,h**) neuron enrichment and EHR method factor *r*_g_ in FinnGen (*n* = 58) and MVP (*n* = 36) across mouse (Zeisel et al. 2018) and two adult human spinal cord atlases (Yadav et al. 2023 and Zhang et al. 2024), using continuous specificity (**e,g**) or top-10% gene sets (**f,h**). For the two human atlases, points show dorsal excitatory (e,f) and dorsal inhibitory (g,h) neuronal classes. All *P* values are two-sided.

## Discussion

In this paper, we propose a diagnosis liability threshold model, in which a diagnosis reflects both disease liability and heritable healthcare engagement, which angles the disease liability threshold for diagnosis in a disease-specific manner. We use 81 EHR diagnoses and matched non-EHR disease measures across multiple biobanks to demonstrate that the model’s hypothesis holds: a lower disease–diagnosis alignment predicts higher genetic sharing with healthcare engagement. We further show that whereas the residual common factor captures BMI- and EA-mediated risk pathways, the EHR method factor retains a BMI- and EA-independent pathway, potentially involving dorsal spinal cord neurons mediating somatosensory and interoceptive signals. Our work enriches our theory of what makes up a diagnosis, with implications for future work as follows.

Our paper provides quasi-experimental evidence that diagnostic policy changes shifted the genetic signal of newly diagnosed dementia and depression cases (**Fig. 1d–f, Extended Data Fig. 1**). While it is known that policy changes can shape who gets diagnosed and bias epidemiological studies^32,48,49^, their direct impact on genetic findings has been hitherto rarely tested. Our results shed new light on recent evidence that broadening diagnostic practice gradually lowers the genetic contribution to autism and ADHD^50^; not only do changes in diagnostic criteria and practice alter the disease liability threshold itself, they also affect how much diagnosis depends on healthcare engagement (**Fig. 1a**). What this means is genetic findings may shift with GWAS and their meta-analyses across the years, and dissecting this shift is paramount to learning whether policy and criteria changes truly update what we count as a disease as opposed to leading to new behavioural biases.

Our paper further provides a starting point for this dissection, the MTMM framework. This approach is not new; psychometrics has long recognised that shared measurement methods create systematic covariance across traits^27,51–54^. Unlike recent multivariate genetic studies that have used correlated-factor^4,40^ and bifactor models^55^ to increase the chance of recovering distinct genetic axes, MTMM ensures the separation of method-specific sharing between diagnoses (healthcare engagement for diagnoses obtained from EHRs in this case) from shared disease aetiology. Notably, this method can also work on non-EHR phenotypes that share an ascertainment method; for example, it may be used to isolate self-report propensity across self-reported disease status of multiple diseases, given the availability of non-self-reports of the same diseases as additional inputs. We therefore anticipate its use in dissecting different sources of genetic contributions to disease phenotypes (diagnoses, self-reports, drug responses etc), and we think its generalizability is limited mostly by the availability of ascertainment stratified GWAS summary statistics. We therefore recommend routine publication of ascertainment-stratified summary statistics, as demonstrated in the PGC 2025 MDD GWAS^34^ and subsequent papers in the PGC^56^.

In terms of modelling, our diagnosis liability threshold model is a deliberate simplification. It assumes a single healthcare engagement liability that is orthogonal to and acts additively with disease liability, to varying extents across diseases, to result in diagnoses. In reality, there are likely multiple processes, from symptom perception and care-seeking to testing and coding, not necessarily orthogonal to disease liability, whose relative roles may vary across diseases, health systems and ancestries. Yet this simplification is what allows us to use available frameworks: with only GWAS summary statistics, an orthogonal, additive method factor is what lets MTMM^15,27^ and GWAS-by-subtraction^35^ approximately identify a healthcare engagement factor from multiple diseases, and remove it from a standard common factor identified with Genomic SEM^5,21^. Orthogonality also makes our estimates conservative, as any healthcare engagement correlated with disease liability is absorbed into the latter. Despite its simplicity, our model makes predictions that data from multiple EHRs and ancestries have attested to: the genetic composition of diagnoses shifts with diagnostic policy (**Fig. 1d–f**), and the ranking of diseases by genetic sharing with the EHR method factor is highly correlated across EHRs and ancestries (**Fig. 3**). Future models may replace the single latent method factor with explicit, individual-level propensity scores for diagnoses^57^, or representations of health trajectories learned from the EHR^58–60^. Anchored on disease measured independently of clinical care, such representations could separate the observation process from the disease process, modelling healthcare engagement as correlated, disease-specific processes rather than one orthogonal factor.

In terms of biology, we find that genetic sharing with the EHR method factor is consistently higher in conditions most reliant on symptom reporting rather than quantitative laboratory tests (**Fig. 3**). This trend holds across multiple health systems and ancestries, and is unlikely to be driven by local policy alone. So what drives this genetic sharing with healthcare engagement? Our finding of the enrichment in dorsal spinal cord neurons **(Extended Data Fig. 4**) offers an intuitive biological explanation: these neurons gate somatosensory, nociceptive and interoceptive signals before they reach the cortex^61–63^, so heritable variation in this circuitry may shape symptom sensitivity^64–67^, whereby heightened awareness of bodily discomfort increases care-seeking and diagnostic recording. This is, however, unlikely to be the full picture. On the genetic side, the factor limitations above restrict power for enrichment tests. On the cellular side, our analyses rely on limited human and mouse expression atlases and standard definitions of cell-type relevance by expression specificity alone^44,68^. Yet trait-relevant genes need not be the most specifically expressed^69^: expression dispersion^70^, co-expression network connectivity^71^ and trait specificity^72^ may also matter. Better identification and well-powered GWAS of healthcare engagement factors, single-cell atlases of human spinal cord, sensory ganglia and other related tissues, and improved methods for detecting varying functional definitions of cell-type relevance may together reveal its fuller biology.

More broadly, our diagnosis liability threshold model suggests a parallel to the omnigenic model of complex traits^73^. Just as most heritability of a trait may lie in peripheral genes acting through a small set of core genes, the heritability of a diagnosis may comprise a small core of effects on disease liability and a far broader periphery of effects on healthcare engagement, however multifaceted, that determine whether disease is recorded. Unlike the omnigenic periphery, this periphery acts on measurement rather than on disease. With current GWAS the two remain indistinguishable, and core effects may be swamped by peripheral ones. The same logic extends beyond EHRs: replacing healthcare engagement with a broader heritable tendency to perceive and report symptoms, which may have neurobehavioural substrates, offers a way to reinterpret GWAS of symptom-based conditions such as depression. As biobanks scale into the millions and systematic measurement error increasingly shapes inference^13–15,74^, it will become increasingly important to release ascertainment-stratified resources and to develop explicit measurement models. In this way, not only will we sharpen inference on genuine shared aetiological pathways, but we will also turn apparent bias into a window onto the behavioural and socioeconomic processes that shape clinical data.

## Methods

### Ethical approval

This research was conducted under the ethical approval from UK Biobank under application 163937.

### Diagnosis liability threshold model and simulations

We modelled the recording of an electronic health record (EHR) diagnosis as a threshold event on a composite liability (**Fig. 1a,g**),

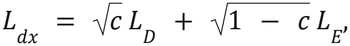

where *L_D_* (disease liability) and *L_E_*(healthcare-engagement liability) are independent standard-normal liabilities with heritabilities *h_D_*^2^ and *h_E_*^2^, whose genetic components (*G_D_* and *G_E_*) have disjoint causal variants. A diagnosis is recorded when *L*_dx_ > *t* = Φ^−1^(1 − *K*) for diagnosis prevalence *K*. The parameter *c* ∈ (0, 1] is the variance share from disease liability, so √*c* = corr(*L*_dx_, *L*_D_) is disease–diagnosis alignment (*c* = 1 recovers the disease liability threshold model). The diagnosis liability-scale heritability is *h*_dx_^2^ = *c h*_D_^2^ + (1 − *c*) *h*_E_^2^, and its genetic correlation with healthcare engagement is

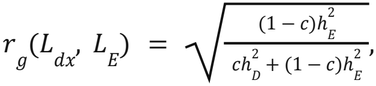

The share of diagnosis genetic variance attributable to healthcare engagement is *r_g_*^2^ = (1 − *c*) *h_E_*^2^ / *h*_dx_^2^.

To validate the analytical results and test factor separation, we simulated genotypes for *N* = 500,000 individuals across *M* = 5,000 independent SNPs (MAF ∼ Uniform(0.05, 0.50)), assigning 500 disjoint causal SNPs per genetic component, with diagnosis prevalence *K* = 0.05 and 20 replicates per parameter combination. Because *r*_g_(*L*_dx_, *L*_E_) depends on the heritability ratio between disease and healthcare engagement *h*_D_^2^/*h*_E_^2^, we fixed *h*_E_^2^ = 0.11 to match the heritability of a constructed healthcare-engagement phenotype (GP test frequency; **Supplementary Methods**) and varied disease heritability across a wide range. For **Fig. 1b**, we crossed disease heritability *h*_D_^2^ ∈ {0.05, 0.10, 0.20, 0.40} with alignment √*c* ∈ {0.40, 0.50, 0.60, 0.70, 0.80, 0.90, 0.95, 0.99}. As only diagnosis heritability (*h*_dx_^2^) is directly observable in EHR data, for **Fig. 1c**, we simulated across √*c* ∈ [0.20, 0.99] and displayed the results according to diagnosis heritability *h*_dx_^2^ ∈ {0.05, 0.10, 0.20, 0.40}. We provide further validation and implementation details in **Supplementary Methods**.

In the multi-disease simulations (**Fig. 2b–d**), we simulated six EHR diagnoses (*c* = 0.90, *K* = 0.05, *h*_D_^2^ = 0.10, *h*_E_^2^ = 0.11) sharing one genetic engagement component and one common pathway with loading λ ∈ {0, 0.2, 0.4, 0.6}, each paired with a non-EHR reference indicator from *L*_D_ alone (*K* = 0.10), across 20 replicates per λ (80 total). We obtained sampling covariance matrices *V* via a 200-block SNP jackknife and fitted models by diagonally weighted least squares (DWLS) in Genomic SEM^3^: a standard single-factor model on the six diagnoses and **a** reference-indicator MTMM model anchoring six freely correlated disease trait factors *T_i_* to the non-EHR reference indicators (residual variances fixed to zero) while isolating an orthogonal EHR method factor loading exclusively on the six diagnoses (**Fig. 2a**). We obtained residual common-factor effects via GWAS-by-subtraction^35^, regressing the standard common factor on the EHR method factor.

### Construction of EHR method factor and *R*_CF21_

To derive an empirical EHR method factor in UK Biobank, we apply MTMM to 18 GWAS (**Supplementary Table 7**) corresponding to nine common diseases, each with an EHR version and a validated non-EHR version derived from EDGAR (a deep learning model for disease liability)^21^. The nine diseases are anaemia, chronic obstructive pulmonary disease, generalised anxiety disorder, diabetes, hyperlipidaemia, hypertension, major depressive disorder, non-alcoholic fatty liver disease and osteoporosis. We assume that each ascertainment method brings its own method effect and that the EHR and non-EHR versions of a disease share the same disease liability, so that genetic sharing found only among the EHR diagnoses defines the EHR method factor. The EHR method factor loadings are positive across all nine EHR diagnoses (0.236–0.474, *P* = 1.2 × 10^−3^ to 4.6 × 10^−1^^7^; **Supplementary Fig. 1a**), with *r_g_* = 0.600 (s.e. 0.058) with the CF21^5^. We performed GWAS-by-subtraction, fitting a single-indicator latent regression of CF21 on the EHR method factor and extracting SNP effects on the orthogonal residual common factor *R*_CF21_ (*r_g_* = −0.0003 with the EHR method factor; *r_g_* = 0.801 with CF21; **Fig. 2d**; **Supplementary Fig. 1b**). We provide full QC and parameter details in **Supplementary Methods**.

### GWAS summary statistics and genetic correlations

We used GWAS summary statistics from five main sources (UKB, FinnGen, MVP, BBJ and PGC). Details of each GWAS and the analyses it is used in are given in **Supplementary Table 7**.

**UK Biobank.** UKB GWAS results are previously reported^21^ and are used mainly to extract the empirical EHR method factor. We calculate the diagnosis–self-report concordance based on UKB data (see below). For the UK Biobank laboratory sensitivity analyses we used Pan-UK Biobank European-ancestry GWAS (**Supplementary Note 3**).

#### EHR-based GWAS of somatic diseases across FinnGen, MVP and BBJ

We focused on 58 diseases with EHR-based GWAS available in FinnGen R13. We started from the 53 somatic diagnoses of our previous EDGAR study^21^, selected for high prevalence (case ratio >5% in UKB and >2.5% in FinnGen). To allow a cross-ancestry comparison with BBJ, we added 23 diagnoses from the BBJ–FinnGen disease pairs reported by Sakaue et al^31^, requiring liability-scale heritability Z > 2 in both biobanks. Of these 76 diagnoses, 58 had a UK Biobank diagnosis–self-report concordance estimate. We found 36 and 26 matched diagnosis GWAS in MVP and BBJ, respectively, and 32 of the 36 MVP diagnoses also had HARE African ancestry GWAS with liability-scale heritability Z > 2.

#### FinnGen Kanta laboratory pairs

We paired each of 25 FinnGen EHR-based diagnosis GWAS with the GWAS of a genetically correlated Kanta quantitative laboratory value (**Supplementary Table 4**). We selected the 16 aligned pairs with |*r_g_*| ≥ 0.40 for primary comparisons (laboratory signs aligned to disease risk; Fig. 3b). We tested diagnosis-versus-laboratory differences across the 16 pairs by two-sided paired *t*-tests, Wilcoxon signed-rank tests and 200-block LDSC jackknife pooled via DerSimonian–Laird random-effects meta-analysis (parallel sensitivity analyses of 15 UK Biobank laboratory values in **Supplementary Note 3** and **Supplementary Fig. 2**; pairing details in **Supplementary Methods**). For the diagnosis–laboratory concordance regression (**Fig. 3c**) we used all 25 pairs.

#### Psychiatric GWAS

We evaluated seven non-EHR clinically ascertained Psychiatric Genomics Consortium (PGC) GWAS, nine EHR-inclusive PGC GWAS^34,56,75–81^ and five FinnGen psychiatric endpoints (**Extended Data Fig. 2a**; eight in **Supplementary Table 3**). Among the non-EHR versions, MDD and bipolar results were taken from the clinical subsets of the latest ascertainment-stratified PGC meta-analyses^34,56^, whereas the remaining five were obtained from earlier, independent PGC waves^82–86^ conducted prior to the incorporation of EHR-linked biobank cohorts. Our cross-outcome regression across psychiatric disorders used 10 EHR-based GWAS spanning six conditions (**Extended Data Fig. 2b**).

We estimated all European-ancestry genetic correlations with LDSC^87^. We estimated trans-ancestry genetic-effect correlations (European with East Asian or African) using Popcorn^88^ (**Fig. 3f,g**; **Supplementary Methods**).

### Two-sample Mendelian randomisation

#### Paired two-sample Mendelian randomization

We performed paired two-sample MR of educational attainment (EA), BMI and ever smoking (Guan et al. 2025 population GWAS^39^, *N* = 397,797–404,670) onto the 16 aligned FinnGen diagnoses and their 14 distinct laboratory values (independent cohorts). Instruments (*P* < 5 × 10^−8^, clumped at *r*^2^ < 0.001 within 10 Mb, non-palindromic, non-MHC) yielded 284 EA, 325 BMI and 81 ever-smoking variants (**Extended Data Fig. 3b,c**; **Supplementary Fig. 3a**). We expressed laboratory effects in sign-aligned laboratory s.d. and converted diagnosis log-ORs to the liability scale. Primary estimates used the multiplicative random-effects inverse-variance-weighted (IVW) estimator. Sample-overlap adjustment^89^ and sensitivity analyses (weighted median, MR-Egger, and UKB-independent GIANT BMI^90^) are provided in **Supplementary Note 8**, Supplementary Fig. 3 and Supplementary Table 5. For factor-as-outcome MR onto the EHR method factor and RCF21 (which share UK Biobank participants with the Guan et al. exposures), we applied MRlap sample-overlap correction using 225 EA (mean F = 48.7), 271 BMI (mean F = 61.1) and 69 ever-smoking (mean F = 43.4) instruments, alongside UKB-independent GIANT BMI sensitivity analyses (Supplementary Note 8; Supplementary Table 5).

### MAGMA tissue and single-cell enrichment

We computed gene-level association statistics and tissue enrichment *β* estimates in MAGMA^43^ using a 35-kb upstream / 10-kb downstream gene window (0-kb sensitivity in **Supplementary Note 9**) across CF21, the EHR method factor, *R*_CF21_, 58 FinnGen diagnoses and 36 MVP diagnoses. For bulk tissue enrichment, we tested all 54 GTEx v8 tissues (log_2_(TPM + 1) across 18,718 genes) using one-sided gene-property analyses conditioning on mean tissue expression and MAGMA default gene covariates (Benjamini–Hochberg FDR across 54 tissues; Extended Data Fig. 4a; **Supplementary Table 6**). We used frontal cortex (BA9), the top brain tissue enriched in CF21, as the per-diagnosis summary of bulk brain enrichment.

We evaluated the 238 cell-type top-10% specificity gene sets across six expression atlases compiled by Bryois et al^45^, including mouse nervous-system atlas of Zeisel et al^91^. We used two adult human spinal cord single-nucleus expression datasets for replication: Yadav et al^46^ (18 adult human spinal cord cell groups) and Zhang et al^47^ (4 adult human lumbar spinal cord neuronal classes), testing both continuous specificity (one-sided gene-property) and top-10% gene sets (**Extended Data Fig. 4b–h**; **Supplementary Methods**).

### Cross-outcome regression analyses

#### Diagnosis–laboratory concordance

We used |*r*_g_| between each of 25 FinnGen diagnoses and its matched Kanta laboratory value (**Supplementary Table 4**) as the first proxy for disease–diagnosis alignment, assuming that laboratory values are proxies of disease liability.

#### Diagnosis–self-report concordance

Among 157,177 unrelated White British participants with linked GP records, we computed concordance as the tetrachoric correlation^92^ (solved via Brent root-finding) between baseline self-reported illness (data-fields 20001 and 20002) and any matching ICD-10 code in linked GP (mapped from Read v2 and CTV3 codes) or hospital inpatient records dated on or before baseline assessment (data-field 53). We included diseases with at least 100 self-reported cases and 100 pre-baseline diagnostic records. Higher concordance means that a self-reported disease is more often also recorded as a diagnosis, which we take to indicate higher disease–diagnosis alignment. We confirmed that this captures the same property as diagnosis–laboratory concordance (**Supplementary Note 4**).

#### Cross-outcome regression

We regressed each outcome’s genetic sharing with the EHR method factor (*r*_g,EHR_) or *R*_CF21_ (*r*_g,*R*CF21_) on one explanatory variable at a time, treating each diagnosis or laboratory value as one observation, with no covariates. The explanatory variables were (1) diagnosis–laboratory concordance across 25 FinnGen diagnoses (**Fig. 3c**) or diagnosis–self-report concordance across 58 FinnGen diagnoses, 36 MVP diagnoses and 10 psychiatric EHR GWAS (**Fig. 3d–e**; **Extended Data Fig. 2b**), and (2) the IVW MR effects of BMI, EA and ever smoking, each fitted separately across 14 distinct Kanta laboratory values and 16 aligned FinnGen diagnoses (**Fig. 4a–d**; **Supplementary Fig. 3**; **Supplementary Table 5**). For (1), our model predicts that diagnoses with lower disease–diagnosis alignment show stronger genetic sharing with healthcare engagement, so *r*_g,EHR_ should fall as concordance rises. For (2), we reason that if a factor reflects BMI- or EA-mediated biology, outcomes more strongly affected by BMI or EA should show stronger genetic sharing with that factor, and unaffected outcomes should show none. The intercept at zero MR effect therefore measures the genetic sharing that the risk factor does not explain.

#### BMI- and EA-adjusted cross-diagnosis regression

We asked whether a factor acts through genes specific to a tissue or cell type. If it does, diagnoses whose heritability is more enriched in that tissue or cell type should show stronger genetic sharing with the factor. Across 58 FinnGen (discovery) and 36 MVP (replication) diagnoses, we correlated each diagnosis’s *r*_g,EHR_ or *r*_g,*R*CF21_ with its MAGMA enrichment *β* (frontal cortex BA9 for bulk brain tissue, **Fig. 4e–h**; 238 tissue and cell-type gene sets, **Extended Data Fig. 4b–d**). To resolve the EHR method factor’s spinal cord signal into finer dorsal and ventral classes, we further evaluated two adult human spinal cord atlases (**Extended Data Fig. 4e–h**). We adjusted for each diagnosis’s *r*_g,BMI_ and *r*_g,EA_, because these explain *r*_g,*R*CF21_ across diagnoses and are themselves brain-enriched traits, so that any remaining association is independent of BMI and EA. We used rank-based partial Spearman correlations (*ρ*, two-sided *t*-test with d.f. = *n* − 4; Fisher-*z* 95% CIs). In FinnGen, we controlled multiple testing by Benjamini–Hochberg FDR within each atlas, level, method and factor. Replication in MVP required the same direction at *P* < 0.05, alongside Benjamini–Hochberg FDR across discovery hits. To confirm that specific disease categories or high-leverage diagnoses do not drive the spinal cord neuron association, we report sensitivity analyses excluding them in **Supplementary Methods**, **Supplementary Note 9** and **Supplementary Fig. 4a**. Replacing the covariates with the MR effects of BMI and EA on each diagnosis gave similar results (**Supplementary Methods**; **Supplementary Note 10**; **Supplementary Fig. 5**).

### Interrupted time series analyses

#### Cohort, policies and incident cases

We tested whether UK GP case-finding incentives shifted diagnosis rates and mean polygenic risk scores (PRS) of newly diagnosed cases among 337,198 unrelated White British UK Biobank participants. We evaluated two major policies: the England Dementia Directed Enhanced Service (DES, launched 1 April 2013) and the UK Quality and Outcomes Framework (QOF) depression indicator DEP1 (introduced 1 April 2006 and retired 1 April 2013). To ensure GP cases were newly diagnosed rather than newly registered in primary care, we required at least one year of GP registration before the first recorded diagnosis^93^. We list curated diagnosis codes for dementia and depression (from CALIBER^94^ and OpenSAFELY^95^) in **Supplementary Table 2**.

#### First-diagnosis rate discontinuity

We computed monthly GP first-diagnosis rates per 1,000 person-years (**Fig. 1d**; **Extended Data Fig. 1a,b**) from GP follow-up time (starting 365 days after GP registration until the participant left the practice, GP data coverage ended or first GP diagnosis). For dementia, we set the analysis window to ±3 years around policy launch to ensure sufficient pre-policy cases (n = 151), with a sensitivity analysis using a ±2-year window (**Supplementary Note 1**). For depression, we used a ±2-year window to limit overlap with other QOF changes (for example, new depression indicators introduced in April 2009^96^). We estimated level jumps at each break from monthly rates by two-segment local linear regression (allowing separate slopes before and after the break), weighted by person-time and a triangular kernel centred at the break, with HC1 standard errors^97^. We defined relative jumps as the level jump divided by the fitted pre-break rate.

#### Polygenic risk score discontinuity

We residualised each PRS on 20 PCs and genotyping array, standardised it to mean 0 and s.d. 1 in the full cohort, and adjusted it within each case group and window for age at diagnosis, age squared and sex. We then estimated the level discontinuity (in s.d.) at the break by two-segment linear regression on first-diagnosis date (allowing separate slopes before and after the break), using ordinary least squares and two-sided Wald tests with HC1 standard errors (**Fig. 1e,f**; **Extended Data Fig. 1c–e**). For the April 2006 depression introduction, we also tested for a break three months after launch because GP incidence showed no immediate change (+1%, *P* = 0.94, versus +41%, *P* = 0.018 at three months; **Extended Data Fig. 1a**). We constructed external PRSs in PRSice-2^98^ from FinnGen dementia, FinnGen depression, EADB 2026 Alzheimer’s disease^33^, and PGC 2025 MDD GWAS^34^. We used UKB-internal depression PRS by 10-fold cross-validation generated in our previous study^21^. Across the full cohort, liability-scale R² against ever-diagnosed status was 7.16–7.30% for the dementia scores (EADB 2026 + APOE 7.16%, FinnGen + APOE 7.26%, APOE ε4 count 7.30%) compared with 0.86% for the 10-fold UKB EHR depression score and 2.38% for the UKB-independent PGC MDD 2025 score. Implementation details, negative-control analyses, and full sensitivity results are provided in **Supplementary Note 1**, **Supplementary Methods** and **Supplementary Tables 1, 2 and 7**.

## Data availability

UK Biobank individual-level data are available to approved researchers via the UK Biobank Access Management System (https://www.ukbiobank.ac.uk/). Public GWAS summary statistics used in this study are available from FinnGen (R13, https://www.finngen.fi/en/access_results), FinnGen Kanta laboratory GWAS (R12), Million Veteran Program (dbGaP accession phs002453), BioBank Japan (https://pheweb.jp/), the Psychiatric Genomics Consortium (https:// pgc.unc.edu/), the European Alzheimer & Dementia Biobank (GWAS Catalog GCST90027158 and GCST90704648), GIANT (https://portals.broadinstitute.org/collaboration/giant/), Guan et al. (2025) within-family GWAS, and Lawrence et al. (2026) CF21 GWAS (full provenance and accessions in **Supplementary Table 7**). Summary statistics for EHR method factor and *R*_CF21_ will be deposited upon publication.

## Code availability

Analysis scripts for the simulations, Genomic SEM factor construction, cross-biobank genetic correlations, interrupted time series regressions, Mendelian randomisation and MAGMA enrichment analyses will be deposited upon publication on Zenodo.

## AI use

The authors used the large language models Claude Opus 5.4–5.6 (https://claude.ai), GPT-6 (https://chat.openai.com/) and Gemini 4 Neon (https://gemini.google.com) for code and language improvements in the preparation of the manuscript. All final content decisions and responsibilities rest with the authors.

## Acknowledgements

Y.D. and N.C. are supported by the SNSF Project Grant CR00-5-242822. We thank the participants and investigators of UK Biobank, FinnGen, the VA Million Veteran Program, BioBank Japan, the Psychiatric Genomics Consortium and the European Alzheimer & Dementia Biobank. The views expressed do not represent those of the Department of Veterans Affairs or the United States Government.

## Author contributions

Y.D. and N.C. conceived the study, interpreted the results and wrote the manuscript. Y.D. designed the analytical framework and performed the analyses. N.C. supervised the study.

## References

1. Jee, Y. H. et al. Dissecting pleiotropy to gain mechanistic insights into human disease. Nat. Rev. Genet. 27, 292–305 (2026).

2. Watanabe, K. et al. A global overview of pleiotropy and genetic architecture in complex traits. Nat. Genet. 51, 1339–1348 (2019).

3. Grotzinger, A. D. et al. Genomic structural equation modelling provides insights into the multivariate genetic architecture of complex traits. Nat. Hum. Behav. 3, 513–525 (2019).

4. Grotzinger, A. D. et al. Mapping the genetic landscape across 14 psychiatric disorders. Nature 649, 406–415 (2026).

5. Lawrence, J. M. et al. Shared Genetic Liability across Systems of Psychiatric and Physical Illness. Nat. Commun. 17, 2993 (2026).

6. Zhang, Z. et al. A scalable approach to characterize pleiotropy across thousands of human diseases and complex traits using GWAS summary statistics. Am. J. Hum. Genet. 110, 1863–1874 (2023).

7. Tanigawa, Y. et al. Components of genetic associations across 2,138 phenotypes in the UK Biobank highlight adipocyte biology. Nat. Commun. 10, 4064 (2019).

8. van Bork, R., Epskamp, S., Rhemtulla, M., Borsboom, D. & van der Maas, H. L. J. What is the p-factor of psychopathology? Some risks of general factor modeling. Theory Psychol. 27, 759–773 (2017).

9. Watts, A. L., Greene, A. L., Bonifay, W. & Fried, E. I. A critical evaluation of the p-factor literature. Nat. Rev. Psychol. 3, 108–129 (2024).

10. True, W. R. et al. Genetic and environmental contributions to healthcare need and utilization: a twin analysis. Health Serv. Res. 32, 37–53 (1997).

11. Leek, J. T. & Storey, J. D. Capturing Heterogeneity in Gene Expression Studies by Surrogate Variable Analysis. PLOS Genet. 3, e161 (2007).

12. Stegle, O., Parts, L., Piipari, M., Winn, J. & Durbin, R. Using probabilistic estimation of expression residuals (PEER) to obtain increased power and interpretability of gene expression analyses. Nat. Protoc. 7, 500–507 (2012).

13. Meng, X.-L. Statistical paradises and paradoxes in big data (I): Law of large populations, big data paradox, and the 2016 US presidential election. Ann. Appl. Stat. 12, 685–726 (2018).

14. Bradley, V. C. et al. Unrepresentative big surveys significantly overestimated US vaccine uptake. Nature 600, 695–700 (2021).

15. Tiego, J. et al. Precision behavioral phenotyping as a strategy for uncovering the biological correlates of psychopathology. Nat. Ment. Health 1, 304–315 (2023).

16. Westreich, D. Berkson’s Bias, Selection Bias, and Missing Data. Epidemiology 23, 159–164 (2012).

17. Hripcsak, G. & Albers, D. J. Next-generation phenotyping of electronic health records. J. Am. Med. Inform. Assoc. 20, 117–121 (2013).

18. Goldstein, B. A., Bhavsar, N. A., Phelan, M. & Pencina, M. J. Controlling for Informed Presence Bias Due to the Number of Health Encounters in an Electronic Health Record. Am. J. Epidemiol. 184, 847–855 (2016).

19. Agniel, D., Kohane, I. S. & Weber, G. M. Biases in electronic health record data due to processes within the healthcare system: retrospective observational study. BMJ k1479 (2018) doi:10.1136/bmj.k1479.

20. Cai, N. et al. The predicament of heritable confounders. Nat. Genet. 1–7 (2026) doi:10.1038/s41588-025-02465-y.

21. Di, Y. & Cai, N. Learning lifetime disease liability reveals and removes genetic confounding in electronic health records. 2026.02.15.26346336 Preprint at 10.64898/2026.02.15.26346336 (2026).

22. Rietkerk, J. & others. Genetic risk effects on psychiatric disorders act in sets. Mol. Psychiatry 10.1038/s41380-026-03976-8 (2026) doi:10.1038/s41380-026-03976-8.

23. Abdellaoui, A. & Verweij, K. J. H. Dissecting polygenic signals from genome-wide association studies on human behaviour. Nat. Hum. Behav. 5, 686–694 (2021).

24. Abdellaoui, A. et al. Socio-economic status is a social construct with heritable components and genetic consequences. Nat. Hum. Behav. 9, 864–876 (2025).

25. Barry, C.-J. S., Gholipourshahraki, T., Kutalik, Z., Vilhjálmsson, B. J. & Agerbo, E. Navigating Selection Bias in Genome-wide Association Studies (GWAS). Brief. Bioinform. (2026).

26. Falconer, D. S. The inheritance of liability to certain diseases, estimated from the incidence among relatives. Ann. Hum. Genet. 29, 51–76 (1965).

27. Eid, M., Lischetzke, T., Nussbeck, F. W. & Trierweiler, L. I. Comparing typological and dimensional approaches to the measurement of personality: A multitrait-multimethod analysis of the CT-C(M-1) model. Psychol. Methods 8, 38–60 (2003).

28. Bycroft, C. et al. The UK Biobank resource with deep phenotyping and genomic data. Nature 562, 203–209 (2018).

29. Kurki, M. I. et al. FinnGen provides genetic insights from a well-phenotyped isolated population. Nature 613, 508–518 (2023).

30. Verma, A. et al. Diversity and scale: Genetic architecture of 2068 traits in the VA Million Veteran Program. Science 385, eadj1182 (2024).

31. Sakaue, S. et al. A cross-population atlas of genetic associations for 220 human phenotypes. Nat. Genet. 53, 1415–1424 (2021).

32. Mason, A. et al. Investigating the impact of primary care payments on underdiagnosis in dementia: A difference-in-differences analysis. Int. J. Geriatr. Psychiatry 33, 1090–1097 (2018).

33. EADB et al. Consensus meta-analysis of genome-wide association studies for Alzheimer’s disease and related dementias. Nat. Genet. 58, 1214–1225 (2026).

34. Adams, M. J. et al. Trans-ancestry genome-wide study of depression identifies 697 associations implicating cell types and pharmacotherapies. Cell 188, 640–652.e9 (2025).

35. Demange, P. A. et al. Investigating the genetic architecture of noncognitive skills using GWAS-by-subtraction. Nat. Genet. 53, 35–44 (2021).

36. Karczewski, K. J. et al. Pan-UK Biobank genome-wide association analyses enhance discovery and resolution of ancestry-enriched effects. Nat. Genet. 57, 2408–2417 (2025).

37. Larsson, S. C. & Burgess, S. Causal role of high body mass index in multiple chronic diseases: a systematic review and meta-analysis of Mendelian randomization studies. BMC Med. 19, 320 (2021).

38. Carter, A. R. et al. Understanding the consequences of education inequality on cardiovascular disease: mendelian randomisation study. BMJ l1855 (2019) doi:10.1136/bmj.l1855.

39. Guan, J. et al. Family-based genome-wide association study designs for increased power and robustness. Nat. Genet. 57, 1044–1052 (2025).

40. Grotzinger, A. D. et al. Genetic architecture of 11 major psychiatric disorders at biobehavioral, functional genomic and molecular genetic levels of analysis. Nat. Genet. 54, 548–559 (2022).

41. Chen, J. et al. Neural–genetic–environmental evidence for a disease factor in mental and physical health multimorbidity. Nat. Commun. 16, 10088 (2025).

42. Karlsson Linnér, R., et al. Multivariate analysis of 1.5 million people identifies genetic associations with traits related to self-regulation and addiction. Nat. Neurosci. 24, 1367–1376 (2021).

43. Leeuw, C. A. de, Mooij, J. M., Heskes, T. & Posthuma, D. MAGMA: Generalized Gene-Set Analysis of GWAS Data. PLOS Comput. Biol. 11, e1004219 (2015).

44. Finucane, H. K. et al. Heritability enrichment of specifically expressed genes identifies disease-relevant tissues and cell types. Nat. Genet. 50, 621–629 (2018).

45. Bryois, J. et al. Genetic identification of cell types underlying brain complex traits yields insights into the etiology of Parkinson’s disease. Nat. Genet. 52, 482–493 (2020).

46. Yadav, A. et al. A cellular taxonomy of the adult human spinal cord. Neuron 111, 328–344 (2023).

47. Zhang, D. et al. Spatial transcriptomics and single-nucleus RNA sequencing reveal a transcriptomic atlas of adult human spinal cord. eLife 12, RP92046 (2024).

48. Couteur, D. G. L., Doust, J., Creasey, H. & Brayne, C. Political drive to screen for pre-dementia: not evidence based and ignores the harms of diagnosis. BMJ 347, f5125 (2013).

49. McLintock, K. et al. The effects of financial incentives for case finding for depression in patients with diabetes and coronary heart disease: interrupted time series analysis. BMJ Open 4, (2014).

50. LaBianca, S. et al. Changes in Genetic Contributions to ASD and ADHD by Year of Diagnosis. JAMA Psychiatry 83, 921–929 (2026).

51. Campbell, D. T. & Fiske, D. W. Convergent and discriminant validation by the multitrait-multimethod matrix. Psychol. Bull. 56, 81–105 (1959).

52. Podsakoff, P. M., MacKenzie, S. B., Lee, J.-Y. & Podsakoff, N. P. Common method biases in behavioral research: A critical review of the literature and recommended remedies. J. Appl. Psychol. 88, 879–903 (2003).

53. Podsakoff, P. M., MacKenzie, S. B. & Podsakoff, N. P. Sources of Method Bias in Social Science Research and Recommendations on How to Control It. Annu. Rev. Psychol. 63, 539–569 (2012).

54. Eid, M., Geiser, C. & Koch, T. Measuring Method Effects: From Traditional to Design-Oriented Approaches. Curr. Dir. Psychol. Sci. 25, 275–280 (2016).

55. Foote, I. F. et al. Uncovering the multivariate genetic architecture of frailty with genomic structural equation modeling. Nat. Genet. 57, 1848–1859 (2025).

56. O’Connell, K. S. Genomics yields biological and phenotypic insights into bipolar disorder. Nature 639, 968–975 (2025).

57. Jeong, M., et al. The Label Is Not the Disease: Recognition Delay in Diagnosis Codes and Its Cost to EHR Case Finding. Preprint at 10.48550/arXiv.2611.36648 (2026).

58. Shmatko, A. et al. Learning the natural history of human disease with generative transformers. Nature 647, 248–256 (2025).

59. Urbut, S. M. et al. A Bayesian framework for longitudinal EHR and genetic discovery. Nature 656, 924–935 (2026).

60. Hager, P. et al. Learning the shared structure of human health across diseases, modalities, and time. 2026.07.07.26357373 Preprint at 10.64898/2026.07.07.26357373 (2026).

61. Todd, A. J. Neuronal circuitry for pain processing in the dorsal horn. Nat. Rev. Neurosci. 11, 823–836 (2010).

62. Peirs, C. & Seal, R. P. Neural circuits for pain: Recent advances and current views. Science 354, 578–584 (2016).

63. Craig, A. D. How do you feel? Interoception: the sense of the physiological condition of the body. Nat. Rev. Neurosci. 3, 655–666 (2002).

64. Barsky, A. J., Goodson, J. D., Lane, R. S. & Cleary, P. D. The amplification of somatic symptoms. Psychosom. Med. 50, 510–519 (1988).

65. Van Den Bergh, O., Witthöft, M., Petersen, S. & Brown, R. J. Symptoms and the body: Taking the inferential leap. Neurosci. Biobehav. Rev. 74, 185–203 (2017).

66. Kato, K., Sullivan, P. F., Evengård, B. & Pedersen, N. L. A population-based twin study of functional somatic syndromes. Psychol. Med. 39, 497–505 (2009).

67. Germundson-Hermanson, D. L. & Osterhout, J. A. When immunity meets the brain: The neural control of sickness. Neuron S0896627326008883 (2026) doi:10.1016/j.neuron.2026.11.013.

68. Lai, Q., Dannenfelser, R., Roussarie, J.-P. & Yao, V. Disentangling associations between complex traits and cell types with seismic. Nat. Commun. 16, 8744 (2025).

69. Weeks, E. M. et al. Leveraging polygenic enrichments of gene features to predict genes underlying complex traits and diseases. Nat. Genet. 55, 1267–1276 (2023).

70. Jamison, B. et al. Beyond the mean: genetic control of gene expression fidelity and dispersion. Preprint at 10.64898/2026.04.01.715853 (2026).

71. Wang, X., Sankararaman, S., Liu, X., Chen, M. & Dahl, A. Cell type-specific coexpression networks funnel genetic risk into core genes. Preprint at 10.64898/2026.11.09.764265 (2026).

72. Spence, J. P. et al. Specificity, length and luck drive gene rankings in association studies. Nature 649, 918–925 (2026).

73. Boyle, E. A., Li, Y. I. & Pritchard, J. K. An expanded view of complex traits: from polygenic to omnigenic. Cell 169, 1177–1186 (2017).

74. De Nadai, A. S., Hu, Y. & Thompson, W. K. Data Pollution in Neuropsychiatry—An Under-Recognized but Critical Barrier to Research Progress. JAMA Psychiatry 79, 97 (2022).

75. Demontis, D. et al. Genome-wide analyses of ADHD identify 27 risk loci, refine the genetic architecture and implicate several cognitive domains. Nat. Genet. 55, 198–208 (2023).

76. Grove, J. et al. Identification of common genetic risk variants for autism spectrum disorder. Nat. Genet. 51, 431–444 (2019).

77. Watson, H. J. et al. Genome-wide association study identifies eight risk loci and implicates metabo-psychiatric origins for anorexia nervosa. Nat. Genet. 51, 1207–1214 (2019).

78. Strom, N. I. Genome-wide analyses identify 30 loci associated with obsessive-compulsive disorder. Nat Genet 57, 1389–1401 (2025).

79. Nievergelt, C. M. et al. Genome-wide association analyses identify 95 risk loci and provide insights into the neurobiology of post-traumatic stress disorder. Nat. Genet. 56, 792–808 (2024).

80. Strom, N. I. et al. Genome-wide association study of major anxiety disorders in 122,341 European-ancestry cases identifies 58 loci and highlights GABAergic signaling. Nat. Genet. 58, 275–288 (2026).

81. Trubetskoy, V. et al. Mapping genomic loci implicates genes and synaptic biology in schizophrenia. Nature 604, 502–508 (2022).

82. Schizophrenia Psychiatric Genome-Wide Association Study (GWAS) Consortium. Genome-wide association study identifies five new schizophrenia loci. Nat. Genet. 43, 969–976 (2011).

83. Nievergelt, C. M. International meta-analysis of PTSD genome-wide association studies identifies sex-and ancestry-specific genetic risk loci. Nat Commun 10, 4558 (2019).

84. International Obsessive Compulsive Disorder Foundation Genetics Collaborative (IOCDF-GC) and OCD Collaborative Genetics Association Studies (OCGAS). Revealing the complex genetic architecture of obsessive-compulsive disorder using meta-analysis. Mol Psychiatry 23, 1181–1188 (2018).

85. Duncan, L. Significant Locus and Metabolic Genetic Correlations Revealed in Genome-Wide Association Study of Anorexia Nervosa. Am J Psychiatry 174, 850–858 (2017).

86. Autism Spectrum Disorders Working Group of The Psychiatric Genomics Consortium. Meta-analysis of GWAS of over 16,000 individuals with autism spectrum disorder highlights a novel locus at 10q24.32 and a significant overlap with schizophrenia. Mol. Autism 8, 21 (2017).

87. Bulik-Sullivan, B. K. et al. LD Score regression distinguishes confounding from polygenicity in genome-wide association studies. Nat. Genet. 47, 291–295 (2015).

88. Brown, B. C., Ye, C. J., Price, A. L. & Zaitlen, N. Transethnic Genetic-Correlation Estimates from Summary Statistics. Am. J. Hum. Genet. 99, 76–88 (2016).

89. Mounier, N. & Kutalik, Z. Bias correction for inverse variance weighting Mendelian randomization. Genet. Epidemiol. 47, 314–331 (2023).

90. The LifeLines Cohort Study et al. Genetic studies of body mass index yield new insights for obesity biology. Nature 518, 197–206 (2015).

91. Zeisel, A. et al. Molecular Architecture of the Mouse Nervous System. Cell 174, 999–1014.e22 (2018).

92. Olsson, U. Maximum Likelihood Estimation of the Polychoric Correlation Coefficient. Psychometrika 44, 443–460 (1979).

93. Lewis, J. D., Bilker, W. B., Weinstein, R. B. & Strom, B. L. The relationship between time since registration and measured incidence rates in the General Practice Research Database. Pharmacoepidemiol. Drug Saf. 14, 443–451 (2005).

94. Kuan, V. et al. A chronological map of 308 physical and mental health conditions from 4 million individuals in the English National Health Service. Lancet Digit. Health 1, e63–e77 (2019).

95. Nab, L. et al. OpenSAFELY : A platform for analysing electronic health records designed for reproducible research. Pharmacoepidemiol. Drug Saf. 33, e5815 (2024).

96. Shaw, E. J., Sutcliffe, D., Lacey, T. & Stokes, T. Assessing depression severity using the UK Quality and Outcomes Framework depression indicators: a systematic review. Br. J. Gen. Pract. 63, e309–e317 (2013).

97. Imbens, G. W. & Lemieux, T. Regression discontinuity designs: A guide to practice. J. Econom. 142, 615–635 (2008).

98. Choi, S. W. & O’Reilly, P. F. PRSice-2: Polygenic Risk Score software for biobank-scale data. GigaScience 8, giz082 (2019).

