## Supplementary Materials for "From disease liability to diagnosis liability: an expanded view of electronic health record genetics"


Yazheng Di[1,*], Na Cai[1,*]

1. Department of Biosystems Science and Engineering, ETH Zurich, Zurich, Switzerland

*Corresponding authors
Correspondence: yazheng.di@bsse.ethz.ch (Y.D.) and na.cai@bsse.ethz.ch (N.C.)

### Contents



#### Supplementary Methods

- Diagnosis liability threshold model simulation specifications and validation
- MTMM simulation specifications and validation
- Quality control and model fit for EHR method factor and $R_{CF21}$
- Interrupted time series linkage and PRS construction
- Selection of diagnosis-matched Kanta laboratory values
- MAGMA gene-level associations, atlas processing and cross-diagnosis sensitivity analyses
- Covariates in the conditioned enrichment regression
- Software and implementation details

#### Supplementary Notes

1 UK primary-care policy screening, dementia ±2-year sensitivity and depression QOF analyses
2 Heterogeneous SNPs and the power of factor GWAS
3 Minimal informed presence or selection bias in 15 UK Biobank laboratory values
4 Diagnosis–laboratory and diagnosis–self-report concordance index the same property
5 Psychiatric disorders stratified by ascertainment source
6 Cross-ancestry replication in BioBank Japan and the MVP HARE African ancestry group
7 Family-based direct and indirect genetic effects
8 Paired diagnosis-versus-laboratory Mendelian randomisation
9 Single-cell and human spinal cord neuron enrichment
10 Brain enrichment with MR-effect covariates

#### Supplementary Figures

1 Structural models of the EHR method factor and of $R_{CF21}$
2 Paired diagnosis-versus-laboratory genetic correlations and tests of informed presence and selection bias across 15 UK Biobank laboratory values
3 Ever-smoking Mendelian randomisation and sensitivity analyses
4 Sensitivity analyses for tissue and single-cell enrichment
5 Brain enrichment adjusted for MR effects instead of genetic correlations
6 Cross-ancestry replication of the concordance gradient

#### Supplementary Tables (provided as a separate file)

1 Interrupted time series analyses of clinical policy changes
2 Clinical diagnosis code lists for interrupted time series analyses
3 Cross-biobank genetic correlations with the EHR method factor and $R_{CF21}$ and diagnosis–self-report concordance
4 FinnGen–Kanta diagnosis–laboratory pairs and UK Biobank 15-laboratory-value decomposition
5 Paired two-sample Mendelian randomisation and MRlap factor-as-outcome analyses
6 MAGMA tissue and single-cell enrichment and cross-diagnosis partial Spearman regressions
7 GWAS used in this study and summary statistics provenance

### Supplementary References

### Supplementary Methods

#### ***Diagnosis liability threshold model simulation specifications and validation***

In all simulations, we fixed healthcare-engagement heritability at $h_E^2 = 0.11$. This value matches the SNP heritability of GP test frequency in UK Biobank ($h^2 = 0.109$, s.e. 0.008), defined as the number of distinct days on which a GP-linked participant had any routine blood test recorded (N = 143,194; rank-based inverse-normal transformed after adjusting for age, sex and GP provider).

We used two simulation grids for **Fig. 1b,c**. For **Fig. 1b**, we crossed four values of disease-liability heritability ($h_D^2 \in \{0.05, 0.10, 0.20, 0.40\}$) with eight alignments ($\sqrt{c} \in \{0.40, 0.50, 0.60, 0.70, 0.80, 0.90, 0.95, 0.99\}$) at $K = 0.05$ (32 cells, 20 replicates per cell, with all cells sharing genotypes and genetic values within a replicate), so that each curve in **Fig. 1b** follows one fixed disease heritability. Simulated liability-scale heritabilities matched the analytical expectation $h_{dx}^2 = c\, h_D^2 + (1 - c)\, h_E^2$ within 0.0019, and genetic correlations with healthcare engagement matched within 0.0032.

For **Fig. 1c**, we instead parameterised the grid by diagnosis heritability, because only diagnosis heritability ($h_{dx}^2$), not latent disease heritability ($h_D^2$), is directly observable in real EHR data. We used four target values of diagnosis heritability ($h_{dx}^2 \in \{0.05, 0.10, 0.20, 0.40\}$) at $K = 0.05$ across alignment $\sqrt{c} \in \{0.20, 0.30, 0.40, 0.50, 0.60, 0.70, 0.80, 0.90, 0.95, 0.99\}$. For each cell, we solved for the implied disease-liability heritability using $h_D^2 = [h_{dx}^2 - (1 - c)\, h_E^2] / c$ and retained the 25 feasible cells satisfying $0.005 \leq h_D^2 \leq 0.90$ (maximum liability-scale $h^2$ deviation 0.0024), so that the curves shown in Fig. 1c directly reflect observable diagnosis heritability.

In addition to these two grids, we validated the analytical expressions of the diagnosis liability threshold model across a 48-cell parameter grid. This grid crossed six values of squared disease-diagnosis alignment ($c \in \{0.50, 0.70, 0.80, 0.90, 0.95, 0.99\}$), four values of disease-liability heritability ($h_D^2 \in \{0.05, 0.10, 0.20, 0.40\}$) and two values of diagnosis prevalence ($K \in \{0.05, 0.30\}$), with 20 replicates per cell, alongside 8 disease-only negative-control cells where diagnosis depended solely on disease liability ($c = 1$). Across all 48 cells, simulated genetic correlations matched the analytical formula within 0.0032, and liability-scale heritabilities matched within 0.0021. In the 8 disease-only negative controls, the mean genetic correlation between diagnosis and healthcare engagement ($r_g$) ranged from −0.003 to −0.001 (s.d. 0.006-0.012).

We computed marginal GWAS statistics by linear regression and converted observed-scale binary heritabilities to the liability scale using the standard Robertson transformation[1,2]. We estimated SNP-heritability and genetic covariance matrices using the independent-SNP method-of-moments estimator $S = (Z^T Z/M - P)\, M/N$, where $Z$ is the matrix of marginal GWAS z-scores across $M$ SNPs, $N$ is the sample size and $P$ is the in-sample phenotypic correlation matrix.

#### ***MTMM simulation specifications and validation***

In the six-disease MTMM simulations, we modelled two distinct shared axes acting at different layers. A shared biological pathway contributed directly to the underlying disease liability of all six diseases. By contrast, a shared healthcare-engagement liability acted only at the diagnosis layer, affecting the six EHR diagnoses but not the underlying diseases or their non-EHR reference indicators.

To keep all genetic components independent, we allocated causal variants across eight disjoint 500-SNP blocks: one block for the shared biological pathway ($G_{path}$), six blocks for disease-specific genetic components ($G_{specific,i}$, one per disease) and one block for shared healthcare engagement ($G_E$). For each disease i, we constructed the disease genetic component as $G_{D,i} = \lambda \, G_{path} + \sqrt{(1 - \lambda^2)} \, G_{specific,i}$ with total disease-liability heritability $h_D^2 = 0.10$, where the pathway loading $\lambda \in \{0, 0.2, 0.4, 0.6\}$ sets the proportion of each disease's genetic variance due to the shared pathway ($\lambda^2$ = 0%, 4%, 16% and 36%, respectively).

From these genetic components, we generated two binary phenotypes per disease. We assigned each disease a binary non-EHR reference indicator generated from disease liability $L_{D,i}$ alone at 10% prevalence, unaffected by healthcare engagement. We also assigned each disease a binary EHR diagnosis generated under the diagnosis liability threshold model at 5% prevalence, combining $L_{D,i}$ with healthcare-engagement liability (heritability $h_E^2 = 0.11$) at squared alignment c = 0.90 (so disease liability explained 90% and healthcare engagement explained 10% of diagnosis liability variance).

To evaluate how accurately the extracted factors recovered each underlying genetic axis (**Fig. 2b,c**), we simulated two continuous benchmark traits that we excluded from model fitting. We generated one benchmark trait from $G_E$ ($h^2 = 0.11$) and the other from $G_{path}$ ($h^2 = 0.50$, chosen to reduce sampling noise when estimating genetic correlations without altering the true $r_g$).

During DWLS estimation in Genomic SEM[3], we bounded diagnosis residual variances above $10^{-6}$ to prevent negative residual variances. Alongside the reference-indicator MTMM model and GWAS-by-subtraction (**Fig. 2a**), we also fitted a second-order MTMM model that extracts a biological common factor directly from the six disease trait factors as a benchmark comparison. All three models converged in all 80 replicates (20 replicates per $\lambda$).

##### *Quality control and model fit for EHR method factor and $R_{CF21}$*

Unless stated otherwise, we restricted all summary-statistic GWAS analyses for genetic-correlation and factor estimation to HapMap3[4] non-MHC SNPs with MAF > 0.05. We placed binary GWAS on the liability scale using effective sample size $N_{eff} = 4 / (1/N_{cases} + 1/N_{controls})$ whenever per-SNP $N_{eff}$ was not already provided. Fitting the reference-indicator MTMM model across all 18 input GWAS by diagonally weighted least squares yielded $\chi^2 = 2{,}909.3$ (d.f. = 99, CFI = 0.991, SRMR = 0.153) with no negative residual variances (Heywood cases) (**Supplementary Fig. 1a**). We computed per-SNP effective sample sizes for the latent factor GWAS as $N_{eff} = (Z/\beta)^2 / [2p(1 - p)]$, where $p$ is the minor allele frequency, taking the genome-wide median across SNPs with MAF 0.10–0.40 and truncating per-SNP $N$ to 0.5–1.1 times the median[5]. The EHR method factor GWAS had median $N_{eff} = 8{,}490$; LDSC $h^2 = 1.066$, s.e. 0.103, intercept 1.029 ($h^2$ exceeds 1 because the Genomic SEM effective sample size is an approximate scaling constant, whereas genetic correlations are scale-invariant).

Residualising the CF21 GWAS as released by Lawrence et al.[6], which retains $Q_{SNP}$-significant variants, on the unpruned EHR method factor GWAS yielded $R_{CF21}$

(**Supplementary Fig. 1b**; median $N_{\text{eff}}$ = 55,697; LDSC $h^2$ = 0.197, s.e. 0.028, intercept 1.011; 26 genome-wide significant SNPs at $P < 5 \times 10^{-8}$ across four independent 1-Mb loci). In a sensitivity analysis, we removed SNPs within 1 Mb of variants with $Q_{\text{SNP}}$ $P < 5 \times 10^{-8}$ from the EHR method factor and from $R_{\text{CF21}}$ (**Supplementary Note 2**).

For Psychiatric Genomics Consortium (PGC) summary statistics, we used per-SNP effective sample size whenever available. In FinnGen, the initial somatic panel comprised 46 common endpoints (case fraction ≥ 2.5%) plus the 7 somatic indicator diseases from the MTMM model (53 total, of which 40 met UK Biobank concordance thresholds). We then added 18 additional BioBank Japan (BBJ)-matched endpoints (8 of the 26 BBJ pairs overlapped the initial 40), giving 58 FinnGen diagnoses in total (**Supplementary Table 7**). In Million Veteran Program (MVP) release 4, we reduced 51 matching phecodes to 49 after removing two duplicated phecodes and to 36 after requiring UK Biobank concordance. For BBJ, we filtered endpoints at liability-scale $h^2$ $Z > 2$, and estimated trans-ancestry genetic correlations with European-ancestry factors using 1000 Genomes Phase 3 European and East Asian reference panels.

##### *Interrupted time series linkage and PRS construction*

Across the 218,843 UK Biobank participants with linked primary-care (GP) records, we computed monthly first-diagnosis rates using each participant’s active GP registration period within each data provider (all four providers had complete coverage throughout our 2004–2016 policy windows). Curated dementia (GP Read v2 and CTV3 codes from CALIBER PH148[7] and OpenSAFELY[8]; hospital ICD-10 F00–F03, F05.1 and G30) and depression (GP Read v2 and CTV3 codes from CALIBER PH149 and OpenSAFELY; hospital ICD-10 F32–F33) code lists, excluding history, resolved, treatment and mapping-artefact codes, appear in **Supplementary Table 2**.

To test whether observed discontinuities were specific to the primary-care policies rather than broader secular trends, we constructed unexposed negative-control groups not covered by each policy: England hospital inpatient diagnoses and Scotland and Wales GP diagnoses for the England Dementia DES, and UK hospital inpatient diagnoses for the depression QOF. We computed hospital first-diagnosis rates using hospital follow-up time across all cohort participants, with each participant’s nation (England, Scotland or Wales) assigned from their UK Biobank assessment centre. In the primary ±3-year Dementia DES window, negative-control case counts were 239 before and 655 after policy launch for England hospital inpatient diagnoses, and 53 before and 92 after for Scotland and Wales GP diagnoses, evaluated at the exact same break dates as the exposed primary-care analyses.

We clumped and scored external polygenic risk scores in PRSice-2 using an LD reference of 10,000 unrelated White British UK Biobank participants, retaining the genome-wide ($P < 1$) score. For dementia “+ *APOE*” composites, we combined each GWAS’s *APOE* rs429358-C and rs7412-T log odds ratios with its polygenic score using joint logistic weights on ever-diagnosed dementia. For the UKB-internal depression score (UK Biobank EHR ICD-10 F32/F33: 35,905 cases and 301,215 controls), we performed 10-fold cross-validation in PLINK[9], fitting GWAS in nine folds and scoring non-ambiguous imputed variants (MAF ≥ 0.05) in the held-out fold, then concatenating scores and residualising on 20 PCs, array and fold indicators. Across the full scored UK Biobank cohort ($N$ = 337,198), liability-scale $R^2$ against ever-diagnosed disease status was 7.30% for *APOE* ε4 count, 7.26% for FinnGen dementia + *APOE*, 7.16% for EADB 2026 + *APOE* and 0.89% for EADB 2026 polygenic-only, compared with 0.86% for the 10-fold UKB EHR depression PRS, 0.74% for FinnGen depression and 2.38% for PGC MDD 2025 excluding UK Biobank (**Supplementary Table 1**).

##### *Selection of diagnosis-matched Kanta laboratory values*

Starting from our somatic diagnosis panel, we identified clinically relevant FinnGen Kanta laboratory measurements based on clinical correspondence, graded from strongest to weakest as a tail-of-measurement definition (grade A), a primary diagnostic test (grade B) or a supportive test (grade C; **Supplementary Table 4**). When multiple candidate laboratory measurements were available for a disease, we retained the single measurement with the highest $|r_g(\text{diagnosis, laboratory})|$. After excluding hyperkalaemia owing to an unstable laboratory $r_g$ estimate (s.e. > 1), this yielded 25 disease–laboratory pairs, from which we selected the 16 primary aligned pairs at $|r_g(\text{diagnosis, laboratory})| \geq 0.40$ (retaining all 25 pairs for the concordance regression).

We paired two laboratory values with two diseases each (NT-proBNP with atrial fibrillation and heart failure; total IgE with atopic dermatitis and dermatitis NOS), giving 14 distinct laboratory measurements across the 16 primary pairs. We sign-aligned laboratory genetic correlations so that positive values corresponded to higher disease risk (flipping eGFR, sodium, haemoglobin, 25-hydroxyvitamin D and faecal calprotectin). For the 200-block LDSC jackknife, we restricted each factor–diagnosis–laboratory triplet to shared SNPs so that both correlations used identical delete blocks.

##### *MAGMA gene-level associations, atlas processing and cross-diagnosis sensitivity analyses*

MAGMA gene-level association statistics used the SNP-wise mean model. The original CF21 study[6] used FUMA with its default 0-kb gene window, whereas our primary analysis used the standard 35-kb upstream / 10-kb downstream regulatory window[10] (we compare the two windows in **Supplementary Note 9**).

For single-cell analyses, we used two specificity metrics. Discrete top-10% marker gene sets are used in broad mouse brain-wide atlases such as Bryois et al., 2020[10] and Zeisel et al., 2018[11]. Continuous expression-specificity scores avoid an arbitrary cutoff and better capture graded expression across finer human spinal cord cell classes. Because the two can differ in sensitivity across species and atlases, we evaluated both metrics uniformly across Zeisel et al. (2018)[11] and the two adult human spinal cord atlases (Yadav et al., 2023[12]; Zhang et al., 2024[13]; **Extended Data Fig. 4e–h**). For Yadav et al. (2023) and Zhang et al. (2024), we took genes with peak mean expression ≥ 0.1, applied a $\log(1 + x)$ transformation and scaled them across cell classes to derive both continuous specificity shares and top-10% gene sets. To resolve the EHR method factor’s spinal cord signal into finer dorsal and ventral classes, we further evaluated two adult human spinal cord atlases (**Extended Data Fig. 4e–h**).

To verify that pain disorders, digestive disorders or a few influential diagnoses did not drive the spinal cord excitatory neuron enrichment, we performed three exclusion sensitivity analyses in FinnGen and MVP (**Supplementary Fig. 4a**). First, we removed 14 FinnGen and 11 MVP pain and musculoskeletal diagnoses (joint pain, dorsalgia, spondylosis, intervertebral disc disorders, soft-tissue disorders, fibroblastic disorders, knee/hip/other osteoarthritis, rheumatoid arthritis, Sjögren syndrome, osteoporosis, other arthritis and migraine). Second, we removed 12 FinnGen and 9 MVP digestive diagnoses (ICD-10 chapter K: chronic gastritis, constipation, diaphragmatic hernia, diverticular disease, functional dyspepsia, haemorrhoids, inguinal hernia, irritable bowel syndrome and gastro-oesophageal reflux disease in both cohorts, plus gastric ulcer, ulcerative colitis and cholelithiasis in FinnGen). Third, we separately removed the three highest-leverage diagnoses in each cohort (FinnGen: hypertension, colon cancer and type 2 diabetes; MVP: inguinal hernia, gastro-oesophageal reflux disease and type 2 diabetes).

##### *Covariates in the conditioned enrichment regression*

In the conditioned cross-diagnosis enrichment regression, we conditioned on each diagnosis’s genetic correlation with BMI and EA rather than on the MR effects of BMI and EA on the diagnosis, because the genetic correlations are the stricter adjustment. To compare the two covariate sets, we regressed the ranks of each factor’s $r_g$ across diagnoses on the ranks of the two covariates and took the $R^2$ (**Supplementary Fig. 5e**). For the EHR method factor, rank $R^2$ was 0.44 in FinnGen and 0.43 in MVP with $r_g$ covariates, compared with 0.38 and 0.24 with MR covariates. For $R_{CF21}$ it was 0.76 and 0.81, compared with 0.55 and 0.68. Conditioning on $r_g$ therefore removes more of the BMI- and EA-related variance. As a sensitivity analysis, we replaced the two covariates with the inverse-variance-weighted MR effects of BMI (269 instruments) and EA (224 instruments) on each of the 58 FinnGen and 36 MVP diagnoses. We selected instruments as for the paired MR analysis and restricted them to variants present in all 94 diagnosis GWAS. All other steps (partial Spearman correlation, Benjamini–Hochberg FDR across 238 cell types in FinnGen, and replication in MVP at $P < 0.05$ with the same sign) were unchanged.

##### *Software and implementation details*

We ran multivariable LDSC, MTMM model fitting and latent-factor GWAS (userGWAS) in Genomic SEM v0.0.5 (lavaan[14] v0.6-18; R v4.2.0) with 500 jackknife blocks for the 18-GWAS MTMM matrix, whereas bivariate LDSC and paired diagnosis–laboratory jackknife differences used ldsc.py v1.0.1 with 200 jackknife blocks. We estimated trans-ancestry genetic correlations between European factors and BBJ or MVP HARE African ancestry diagnoses in Popcorn v1.0.0. We estimated liability-scale $h^2$ of MVP HARE African ancestry diagnoses with LD scores computed from 1000 Genomes Phase 3 African-ancestry samples ($n = 661$). We clumped and scored polygenic risk scores in PRSice-2 v2.3.5 and ran all UK Biobank individual-level GWAS and 10-fold cross-validated depression scores in PLINK v2.0. We performed two-sample Mendelian randomisation and overlap-corrected factor-outcome analyses in TwoSampleMR[15] v0.7.14 and MRlap[16] v0.0.3.3. We ran gene-level and tissue/cell-type enrichment analyses in MAGMA v1.10.

### Supplementary Notes

#### ***Supplementary Note 1: UK primary-care policy screening, dementia ±2-year sensitivity and depression QOF analyses***

To identify UK primary-care policy changes that directly incentivised active case-finding for previously undiagnosed patients, we reviewed published UK Quality and Outcomes Framework (QOF) guidance and business rules, NICE clinical guidelines and NHS Enhanced Service specifications during the UK Biobank GP follow-up period. Most UK primary-care policies targeted routine management of already-diagnosed patients, administrative register definitions or diagnostic confirmation rules rather than active case-finding. A few other policies affected screening or detection, including the 6-month 2014 England Dementia Identification Scheme, routine blood-pressure recording age-threshold adjustments (ages 40–44 in 2013–2014) and the 2006 chronic kidney disease eGFR reporting rollout. Each was precluded from standalone interrupted time series analysis by insufficient incident cases, absence of a detectable incidence discontinuity in UK Biobank, or simultaneous introduction of new administrative diagnosis codes. Consequently, only three active case-finding interventions met all requirements for interrupted time series analysis: the England Dementia Directed Enhanced Service (April 2013) and the UK Depression QOF indicator DEP1 introduction (April 2006) and retirement (April 2013).

In the ±2-year sensitivity analysis for the England Dementia DES (1 April 2011–31 March 2015; 123 pre-policy and 344 post-policy England GP cases), the GP first-diagnosis rate jump was +68% ($P = 0.034$). England GP PRS drops were smaller and less precise but remained directionally consistent (EADB 2026 −0.59 s.d., $P = 0.036$; *APOE* ε4 −0.58 s.d., $P = 0.050$; FinnGen −0.51 s.d., $P = 0.065$), whereas England hospital inpatient diagnoses again showed no discontinuity (all $P \geq 0.58$; **Supplementary Table 1**).

We also examined depression diagnosis in the UK across the introduction (April 2006) and retirement (April 2013) of UK primary-care Quality and Outcomes Framework (QOF) case-finding indicators (**Extended Data Fig. 1**). Following the April 2006 introduction, the UK GP first-diagnosis rate remained flat in April (+1%, $P = 0.94$) and jumped three months later in July 2006 (+41%, $P = 0.018$; hospital inpatient −3%, $P = 0.52$; **Extended Data Fig. 1a**), whereas the April 2013 retirement produced no significant discontinuity (+7%, $P = 0.31$; **Extended Data Fig. 1b**). Consistent with lower polygenic prediction accuracy and more complex multi-indicator policy changes for depression, we observed weak shifts for GP diagnoses of depression restricted to a UKB-internal EHR depression PRS (−0.20 s.d., $P = 0.003$ at July 2006; +0.15 s.d., $P = 0.051$ at April 2013 retirement; **Extended Data Fig. 1c–e**), with no clear discontinuity using external depression GWAS[17] to train the PRS. These changes occurred in GP diagnoses and not in hospital inpatient diagnoses, indicating that they reflect the primary-care policy rather than a broader secular trend in depression awareness or diagnosis.

#### ***Supplementary Note 2: Heterogeneous SNPs and the power of factor GWAS***

Our main analyses used the CF21 GWAS as released by Lawrence et al.[6], which retains $Q_{SNP}$-significant variants, and the unpruned EHR method factor GWAS. We applied $Q_{SNP}$ pruning only in a sensitivity analysis. Before pruning, the EHR method factor GWAS had two genome-wide significant loci (at 10q22 *HK1* and 6p22.2); neither survived pruning, and its GWAS has limited power in any case. In this note, we explain what $Q_{SNP}$ tests, how pruning affects each of our factors, and why the EHR method factor GWAS has limited power regardless of pruning. Together, these points explain why our conclusions rest on genetic correlations and cross-diagnosis regressions rather than on individual factor loci.

A factor GWAS in Genomic SEM estimates, for each SNP, the effect that acts through the factor. The model assumes that the SNP reaches every indicator through the factor, in proportion to the indicator's loading. $Q_{SNP}$ tests this assumption. It is a $\chi^2$-distributed heterogeneity statistic, analogous to the Q statistic of meta-analysis[3], with degrees of freedom equal to the number of indicators minus one (https://github.com/GenomicSEM/GenomicSEM/wiki/5.-Multivariate-GWAS). A large $Q_{SNP}$ means that the SNP acts on one or a few indicators rather than through the factor. Such SNPs “can be flagged as likely to confer disproportionate liability toward individual traits”. The Genomic SEM tutorial recommends removing SNPs below a $Q_{SNP}$ *P*-value threshold (for example $P < 5 \times 10^{-8}$) from factor GWAS results, together with SNPs in LD with them. In their paper, Lawrence et al. applied this rule when interpreting CF21 loci (though their released CF21 summary statistics retain QSNP-significant variants), and in our sensitivity analysis we removed SNPs with QSNP P < 5 × 10−8 (and those within 1 Mb of them) from the EHR method factor and from RCF21 (for $R_{CF21}$, the union of the CF21 and EHR method factor $Q_{SNP}$ regions). This removal changed the genetic correlations of the factors across the FinnGen diagnoses and Kanta laboratory values in Fig. 3 by at most 0.044.

Both genome-wide significant loci of the EHR method factor (10q22 *HK1* and 6p22.2) had large $Q_{SNP}$ and acted mainly through the anaemia and diabetes EHR diagnoses. None remained after removal. We derived $R_{CF21}$ by GWAS-by-subtraction (**Supplementary Fig. 1b**). With two GWAS and two SNP paths, that model has no degrees of freedom left for a $Q_{SNP}$ test. It inherits the heterogeneous SNPs of CF21 and of the EHR method factor.

A factor GWAS can also be small even when its input GWAS are large. The Genomic SEM tutorial estimates the expected sample size of a factor ($\hat{N}$) from the factor GWAS itself (https://github.com/GenomicSEM/GenomicSEM/wiki/4.-Common-Factor-GWAS). In Grotzinger et al., the effective sample size of the first-order factors ranged from 19,108 (compulsive factor) to 455,340 (internalizing factor)[18]. The EHR method factor is a small part of each EHR diagnosis (loadings 0.24–0.47; **Supplementary Fig. 1a**). Its effective sample size is about 8,500, although each input GWAS has about 337,000.

We did not use the factors as exposures in Mendelian randomisation. The cross-diagnosis regressions test this mediation indirectly, from BMI or educational attainment, or from brain cell types, through the factor to the diagnosis (**Fig. 4i**). All genome-wide significant variants for the EHR method factor showed significant heterogeneity in Genomic SEM ($Q_{SNP}$), with effects concentrated on individual EHR indicators rather than acting through the factor. Such variants violate the exclusion restriction. After removing $Q_{SNP}$ regions (±1 Mb), the EHR method factor had no genome-wide significant locus and $R_{CF21}$ had one independent instrument (rs7843666, explaining 0.06% of factor variance). A second lead variant 1.2 Mb away in the 8p23.1 inversion (rs11249934) is in linkage disequilibrium with it ($r^2 = 0.26$ in 1000 Genomes Europeans) and clumping removed it. With this single instrument, the minimum effect detectable with 80% power was a median of 0.86 liability-scale SD per SD of the factor across the 16 diagnoses. Detecting mediation would require the factor to carry more than the entire total effect of BMI (median 106%) or educational attainment (median 247%) on the diagnosis. A mediation analysis through the factors was therefore neither valid nor adequately powered.

#### ***Supplementary Note 3: Minimal informed presence or selection bias in 15 UK Biobank laboratory values***

The FinnGen–Kanta comparison in the main text (**Fig. 3b–c**) shows that clinical diagnoses carry substantially stronger genetic correlations with both EHR method factor and $R_{\text{CF21}}$ than do their matched quantitative laboratory measurements. Because clinicians themselves collect Kanta laboratory measurements during routine clinical care, two mechanisms could still introduce healthcare-engagement signal into EHR laboratory GWAS: *selection bias*[19] (individuals who have a blood test ordered differ genetically from the general population) and *informed presence bias*[20] (among individuals who are tested, clinicians often order GP measurements during symptomatic episodes or follow-up visits, whereas research protocols collect measurements independently of clinical presentation).

To separate these two mechanisms directly, we analysed 15 laboratory values measured both in UK Biobank primary-care (GP) records and at the standardised UK Biobank baseline assessment centre: HbA1c, creatinine, haemoglobin, total cholesterol, LDL cholesterol, γ-glutamyltransferase (GGT), urate, alanine aminotransferase (ALT), eosinophil count, platelet count, white blood cell count, triglycerides, total bilirubin, alkaline phosphatase and urea (per-laboratory-value $N$ = 10,150–90,180 for GP records and 9,723–85,835 for assessment-centre values in the same GP-tested participants). For each laboratory value, we collapsed pre-visit GP records to a same-day median and then a per-person median. We residualised both GP values and same-participant assessment-centre values on age at measurement, age squared, sex and GP data provider, applied a rank-based inverse-normal transformation and analysed them by linear regression in PLINK (HapMap3 SNPs, 20 genetic PCs and genotyping array in the unrelated White British cohort). We assessed testing selection by comparing the GP-tested assessment-centre GWAS against Pan-UKB European-ancestry GWAS of the same assessment-centre laboratory values[21] ($N$ = 399,286–407,994). We estimated differences in LDSC $r_g$ with the EHR method factor and $R_{\text{CF21}}$ per laboratory value using the 200-block jackknife on shared SNPs and pooled them across the 15 laboratory values using both DerSimonian–Laird random-effects and inverse-variance fixed-effect meta-analysis (**Supplementary Table 4**).

Across the 15 laboratory values, neither mechanism produced a detectable shift on the EHR method factor (**Supplementary Fig. 2b–c**). Under random-effects pooling (matching **Fig. 3b**), comparing GP-recorded values with assessment-centre values in the same GP-tested participants (informed presence) gave $\Delta\ r_g = +0.017$ (s.e. 0.012, $P = 0.16$). Comparing GP-tested participants' assessment-centre values with all Pan-UKB participants (selection bias) gave $\Delta\ r_g = +0.004$ (s.e. 0.013, $P = 0.73$). Fixed-effect pooled estimates and paired *t*-tests were virtually identical (**Supplementary Table 4**). For RCF21, informed presence showed a minimal shift (random-effects Δ rg = +0.022, s.e. 0.014, P = 0.10; fixed-effect Δ rg = +0.027, P = 0.011; Supplementary Fig. 2b), and selection bias showed only a small shift in the opposite direction ($\Delta\ r_g = -0.028$, s.e. 0.012, $P = 0.022$), consistent with modest collider attenuation when conditioning on having been tested. Both shifts are an order of magnitude smaller than the diagnosis-versus-laboratory gap observed in FinnGen–Kanta (EHR method factor $\Delta = +0.183$; $R_{\text{CF21}}\ \Delta = +0.235$). Excess healthcare-engagement bias therefore enters mainly when a clinical diagnosis is recorded, not through laboratory testing or measurement timing.

#### ***Supplementary Note 4: Diagnosis–laboratory and diagnosis–self-report concordance index the same property***

We use two empirical proxies for disease–diagnosis alignment (**Methods**). Diagnosis–laboratory concordance is $|r_g|$ between a FinnGen diagnosis and its matched Kanta laboratory value, and diagnosis–self-report concordance is the tetrachoric correlation between self-reported illness and EHR diagnosis in UK Biobank. The two come from different data, biobanks and statistics. If both track disease–diagnosis alignment, they should agree with each other and explain the same variance in $r_{g,EHR}$.

Of the 25 diagnosis–laboratory pairs, 21 also had a diagnosis–self-report concordance estimate. Three diagnoses (non-alcoholic fatty liver disease, hyponatraemia and allergic conjunctivitis) had no matching self-report code, and heart failure had fewer than 100 self-reported cases. Across these 21 diagnoses, the two proxies were positively correlated ($\rho = 0.45$, $P = 0.043$), and both were negatively associated with $r_{g,EHR}$, though only the diagnosis-laboratory concordance is significantly so (diagnosis–laboratory concordance $\rho = -0.49$, $P = 0.023$; diagnosis–self-report concordance $\rho = -0.26$, $P = 0.25$). In ordinary least squares regressions of $r_{g,EHR}$, diagnosis–laboratory concordance alone explained $R^2 = 0.24$ and diagnosis–self-report concordance alone $R^2 = 0.05$. Adding diagnosis–self-report concordance to diagnosis–laboratory concordance left $R^2$ unchanged ($\Delta R^2 < 0.001$, $F$-test $P = 0.95$), whereas adding diagnosis–laboratory concordance to diagnosis–self-report concordance increased $R^2$ by 0.19 ($P = 0.048$). Altogether, our results demonstrate that while both proxies capture disease-diagnosis alignment, the former captures it better than the latter, consistent with our expectations that laboratory measures of disease-relevant biomarkers are better proxies of disease liability than self-reports[22–24].

The variance in $r_{g,EHR}$ explained by diagnosis–self-report concordance is therefore contained in that explained by diagnosis–laboratory concordance. We conclude that the two proxies index the same property, disease–diagnosis alignment, which allows diagnosis–self-report concordance to extend the test to diagnoses without a matched laboratory value (**Fig. 3d,e**).

#### ***Supplementary Note 5: Psychiatric disorders stratified by ascertainment source***

Although CF21 rests mainly on somatic rather than psychiatric diseases, we also tested how the EHR method factor and $R_{\mathrm{CF21}}$ behave across psychiatric disorders stratified by ascertainment source (**Extended Data Fig. 2a**; **Supplementary Table 3**). For disorders with available non-EHR PGC GWAS, EHR-method genetic sharing was low or near zero (with a modest signal in depression). By contrast, PGC meta-analyses that include EHR cohorts, as well as FinnGen EHR diagnoses, showed higher EHR-method genetic sharing (**Extended Data Fig. 2a**). Consistent with the pattern seen in somatic diseases, UK Biobank diagnosis–self-report concordance predicted EHR-method genetic sharing ($\rho = -0.75$, $P = 0.013$) in psychiatric disorders as well: from insomnia, anxiety and depression at the high-sharing end to schizophrenia, which had the highest concordance and near-zero sharing. Residual genetic sharing showed no significant relationship ($\rho = -0.50$, $P = 0.14$; **Extended Data Fig. 2b**).

#### ***Supplementary Note 6: Cross-ancestry replication in BioBank Japan and the MVP HARE African ancestry group***

Across the 26 diseases matched between BioBank Japan (BBJ) and FinnGen, trans-ancestry genetic correlations with the EHR method factor agreed closely with European FinnGen estimates (Spearman $\rho = 0.81$, $P = 5.2 \times 10^{-7}$; Pearson $r = 0.72$; slope 0.79, s.e. 0.16; **Fig. 3f**). Within this 26-disease subset, however, the correlation between $r_{\mathrm{g}}$(diagnosis, EHR method factor) and UK Biobank diagnosis–self-report concordance was weak and non-significant in BBJ ($\rho = -0.24$, $P = 0.24$; **Supplementary Fig. 6a**).

This attenuation reflects range restriction in terms of diagnosis–self-report concordance in the 26 BBJ-matched diseases rather than a difference in underlying mechanism. Requiring liability-scale $h^2$ $Z > 2$ in BBJ preferentially retained well-defined clinical conditions whose UK Biobank diagnosis–self-report concordance is compressed near the top of the scale (range 0.47–1.00, median 0.88, mean 0.84, s.d. 0.15), compared with the broader 58-disease FinnGen panel (range 0.21–1.00, median 0.70). FinnGen itself showed the same non-significant concordance relationship when restricted to the exact same 26 diseases ($\rho = -0.27$, $P = 0.18$; OLS slope −0.13, s.e. 0.16, $P = 0.43$; **Supplementary Fig. 6b**), confirming that range restriction explains the weaker slope in BBJ.

In the MVP HARE African ancestry group, 32 of the 36 MVP diagnoses had liability-scale $h^2$ $Z > 2$. Their trans-ancestry genetic correlations with the EHR method factor tracked MVP European estimates (Spearman $\rho = 0.55$, $P = 0.0011$; slope 0.82, s.e. 0.23; **Fig. 3g**) but were lower on average (inverse-variance-weighted difference −0.20, s.e. 0.03). When testing the correlation between $r_{g,EHR}$ and diagnosis–self-report concordance, the MVP African estimates had the same direction as in MVP European ancestry but were not significant ($\rho = -0.28$, $P = 0.12$; **Supplementary Fig. 6c**). Unlike in BBJ, range restriction does not explain this, as MVP European estimates for the same 32 diagnoses strongly tracked concordance ($\rho = -0.71$, $P = 4.5 \times 10^{-6}$; **Supplementary Fig. 6d**). The weaker association is consistent with lower power, as the MVP HARE African estimates were less precise (median s.e. 0.18 versus 0.07) and lower on average (mean 0.13 versus 0.34).

#### ***Supplementary Note 7: Family-based direct and indirect genetic effects***

To complement the Mendelian randomisation analyses, we evaluated LDSC genetic correlations of the EHR method factor and $R_{\mathrm{CF21}}$ with within-family direct genetic effects and indirect genetic effects (average non-transmitted coefficients, which also capture assortative mating and residual population stratification) across seven health-relevant and socioeconomic traits from Guan et al. (2025) (**Extended Data Fig. 3a**). Consistent with $R_{\mathrm{CF21}}$ capturing risk-factor-mediated pathways, $R_{\mathrm{CF21}}$ showed larger $|r_{\mathrm{g}}|$ than the EHR method factor with direct genetic effects across all seven traits, including body mass index ($r_{\mathrm{g},R\mathrm{CF21}} = 0.44$, s.e. 0.08 versus $r_{\mathrm{g,EHR}} = 0.10$, s.e. 0.09), self-rated health (−0.68, s.e. 0.13 versus −0.12, s.e. 0.12), ever-smoking (0.51, s.e. 0.17 versus 0.12, s.e. 0.15) and educational attainment (−0.30, s.e. 0.16 versus −0.07, s.e. 0.15). By contrast, indirect genetic effects on educational attainment correlated substantially with both factors ($r_{\mathrm{g},R\mathrm{CF21}} = -0.59$, s.e. 0.17; $r_{\mathrm{g,EHR}} = -0.43$, s.e. 0.13).

#### ***Supplementary Note 8: Paired diagnosis-versus-laboratory Mendelian randomisation***

Under a genuine causal pathway from BMI, educational attainment (EA) or smoking to disease liability, two-sample Mendelian randomisation (MR) effects should be directionally consistent and comparable whether EHR diagnostic codes or objective, diagnosis-matched laboratory values measure disease. Across the 16 aligned FinnGen–Kanta pairs (14 distinct laboratory values), paired two-sample MR of EA (284 instruments; **Extended Data Fig. 3b**) and BMI (325 instruments; **Extended Data Fig. 3c**) showed consistent, significant effects on both diagnoses and matched laboratory values primarily for metabolic traits: type 2 diabetes (fasting glucose), non-alcoholic fatty liver disease (ALT) and gout (urate) (**Supplementary Table 5**).

In contrast, non-metabolic conditions, most notably cardiorenal diseases such as atrial fibrillation (NT-proBNP), heart failure (NT-proBNP) and chronic kidney disease (eGFR), showed strong MR effects on diagnostic codes that attenuated sharply or vanished on their matched laboratory measurements (cardiorenal paired t-test for diagnosis minus laboratory value: BMI t = 7.87, $P = 0.016$; EA t = −4.76, $P = 0.042$; across all 16 pairs: BMI t = 2.73, $P = 0.015$; GIANT BMI t = 2.38, $P = 0.031$; ever-smoking t = 2.27, $P = 0.038$; **Extended Data Fig. 3b,c**; **Supplementary Fig. 3**; **Supplementary Table 5**). These paired contrasts show that BMI and EA have causal effects on underlying disease liability mainly for metabolic traits, whereas MR effects on non-metabolic EHR diagnoses substantially exceed those on matched objective laboratory values.

Because a substantial share of $r_{\mathrm{g},R\mathrm{CF21}}$ across EHR diagnoses remained unexplained by BMI and EA MR effects (positive intercept at zero MR effect; **Fig. 4c,d**), we also evaluated ever smoking (81 instruments, mean F = 43.1 for paired FinnGen–Kanta MR; 69 instruments, mean F = 43.4 for MRlap factor-as-outcome MR) as an additional established upstream risk factor (**Supplementary Fig. 3a–c**; **Supplementary Table 5**). Although ever smoking showed significant overlap-corrected MRlap effects on both $R_{\mathrm{CF21}}$ ($\beta = 0.24$, s.e. = 0.086, $P = 0.0054$) and the EHR method factor ($\beta = 1.18$, s.e. = 0.213, $P = 3.3 \times 10^{-8}$), its outcome-level MR effects did not significantly predict factor genetic sharing across either laboratory measurements ($R_{\mathrm{CF21}}$ Spearman $\rho = 0.17$, $P = 0.56$, OLS intercept +0.07; EHR method factor $\rho = 0.29$, $P = 0.32$; **Supplementary Fig. 3b**) or EHR diagnoses ($R_{\mathrm{CF21}}$ $\rho = 0.19$, $P = 0.47$, intercept +0.29; EHR method factor $\rho = 0.26$, $P = 0.32$; **Supplementary Fig. 3c**). With smoking added, a substantial share of $r_{g,RCF21}$ across EHR diagnoses remains diagnosis-specific and unexplained by BMI, EA, or smoking MR effects.

To verify that UK Biobank sample overlap or horizontal pleiotropy did not drive our paired two-sample MR results, we performed two sets of sensitivity analyses. First, we repeated the paired diagnosis-versus-laboratory MR using a UKB-independent BMI GWAS (GIANT[25]; 67 instruments, mean $F = 67.5$; **Supplementary Fig. 3d**), removing MHC variants and variants with sample size below two-thirds of the maximum and restricting outcome allele frequencies to 0.01–0.99. Second, across all 120 exposure–outcome pairs, we compared our primary IVW estimates against weighted median and MR-Egger regression (**Supplementary Fig. 3e–f**). For MR analyses treating the EHR method factor and $R_{CF21}$ as outcomes, where Guan et al. (2025)[26] exposures share UK Biobank participants, we used MRlap to correct for sample overlap, weak-instrument bias and winner’s curse, alongside standard IVW, weighted median, MR-Egger and UKB-independent GIANT BMI checks (52 instruments, mean $F = 72.1$; **Supplementary Table 5**).

#### ***Supplementary Note 9: Single-cell and human spinal cord neuron enrichment***

To resolve cell types underlying the BMI- and EA-independent brain enrichment of the EHR method factor, we repeated the BMI- and EA-adjusted cross-diagnosis regression across the 238 top-10% expression-specificity gene sets compiled by Bryois et al. (2020)[10], comprising 37 GTEx bulk tissues and 201 nervous-system cell types from five single-cell/single-nucleus RNA-seq atlases (Zeisel et al., 2018[11]: 39 mouse central and peripheral nervous-system cell types; Saunders et al., 2018[27]: 88 mouse brain cell types; Lake et al., 2018[28]: 35 adult human brain cell types; Skene et al., 2018[29]: 24 mouse brain cell types; and Habib et al., 2017[30]: 15 adult human brain cell types).

Across 238 regression tests in FinnGen ($n = 58$ diagnoses), 10 categories reached Benjamini–Hochberg FDR < 0.05 for the EHR method factor and one for $R_{CF21}$ (**Extended Data Fig. 4b**). The 10 included Zeisel mouse spinal cord excitatory and inhibitory neurons. Of these, Zeisel spinal cord excitatory neurons showed nominal replication with concordant direction in MVP ($n = 36$ diagnoses; FinnGen partial $\rho = 0.45$, $P = 5.2 \times 10^{-4}$, $q_{238} = 0.025$; MVP partial $\rho = 0.46$, $P = 0.0057$, 10-test BH $q = 0.057$; **Extended Data Fig. 4c–d**). In contrast, $R_{CF21}$ showed no association with this cell type (FinnGen $\rho = 0.02$, $P = 0.88$; MVP $\rho = 0.05$, $P = 0.77$). The spinal cord excitatory neuron association persisted after excluding all pain and musculoskeletal diagnoses (FinnGen $n = 44$, $\rho = 0.36$, $P = 0.018$; **Supplementary Fig. 4a**), so pain-related disorders do not drive it. It also persisted after excluding all digestive diagnoses (FinnGen $n = 46$, $\rho = 0.33$, $P = 0.026$; MVP $n = 27$, $\rho = 0.57$, $P = 0.0031$; **Supplementary Fig. 4a**) and after excluding the three highest-leverage diagnoses (FinnGen $n = 55$, $\rho = 0.52$, $P = 7.0 \times 10^{-5}$; MVP $n = 33$, $\rho = 0.55$, $P = 0.0014$; **Supplementary Fig. 4a**).

The direct brain-tissue enrichment of CF21 (**Extended Data Fig. 4a**) depends on the window of SNPs around per gene used in the MAGMA gene property analysis. The original CF21 study reported no GTEx tissue passing multiple-testing correction with a 0-kb window (**Supplementary Methods**). On the SNP set shared across the three factors, the 0-kb window yielded 7 brain tissues at FDR < 0.05, whereas the 35/10-kb window yielded 11 brain tissues at FDR < 0.05 (Supplementary Table 6). On the SNP set shared by the three factors, CF21 tissue enrichment was highly consistent between the two windows (Pearson $r = 0.95$ for $-\log_{10} P$ across 54 tissues; **Supplementary Fig. 4b**). We therefore conclude that

CF21 carries a brain enrichment signal but statistical significance is sensitive to gene window choice.

We further tested this signal in two independent adult human spinal cord snRNA-seq atlases. In Yadav et al. (2023) (18 broad neuronal and glial classes evaluated with both top-10% gene sets and continuous expression specificity; 36 tests total), BMI- and EA-adjusted EHR-method genetic sharing tracked disease enrichment in dorsal inhibitory neurons (FinnGen partial $\rho = 0.53$, $P = 3.0 \times 10^{-5}$; MVP $\rho = 0.39$, $P = 0.023$) and dorsal excitatory neurons (FinnGen $\rho = 0.43$, $P = 9.0 \times 10^{-4}$; MVP $\rho = 0.32$, $P = 0.068$) under continuous specificity (**Extended Data Fig. 4e–h**). In Zhang et al. (2024) (four adult human lumbar spinal cord neuronal classes), the dorsal inhibitory neuron association replicated across both biobanks (FinnGen $\rho = 0.30$, $P = 0.026$; MVP $\rho = 0.51$, $P = 0.0020$; **Extended Data Fig. 4g**), while dorsal excitatory neurons replicated in MVP ($\rho = 0.41$, $P = 0.016$) with a concordant non-significant trend in FinnGen ($\rho = 0.21$, $P = 0.12$; **Extended Data Fig. 4e**). Direct MAGMA single-cell enrichment of the EHR method factor and $R_{\mathrm{CF21}}$ GWAS was null across all three atlases (minimum $q = 0.072$; **Supplementary Fig. 4c**), consistent with limited factor-GWAS power. The cross-diagnosis regression instead uses variation in $r_{\mathrm{g}}$ across diagnoses, which is far less sensitive to factor-GWAS power. Across atlases and biobanks, it points to dorsal spinal cord neuron-specific genes, most consistently those of inhibitory neurons, as contributors to EHR-method genetic sharing (**Supplementary Table 6**).

A cell-type association across diagnoses could arise simply because a subset of diagnoses has heritability enriched in that cell type and also loads on the EHR method factor. To test this, we repeated the cross-diagnosis partial correlation (adjusted for genetic correlations with BMI and educational attainment) after removing every diagnosis whose own heritability was nominally enriched in the tested cell type (MAGMA $P < 0.05$). For spinal cord excitatory neurons, this removed five diagnoses in FinnGen and six in MVP, mostly pain and musculoskeletal diagnoses, and the association held (FinnGen $\rho = 0.41$, $P = 0.003$; MVP $\rho = 0.36$, $P = 0.06$). The diagnoses whose heritability is enriched in that cell type therefore do not explain the spinal cord excitatory neuron association.

Lastly, we directly tested MAGMA enrichment in Zeisel spinal cord neurons for CF21, the EHR method factor, $R_{\mathrm{CF21}}$, BMI and educational attainment (**Supplementary Fig. 4d**). CF21 was enriched in both excitatory ($\beta = 0.095$, $P = 2.4 \times 10^{-4}$, $q = 0.0046$, Benjamini–Hochberg across 39 Zeisel cell types) and inhibitory neurons ($\beta = 0.075$, $P = 0.0033$, $q = 0.021$), as were BMI and educational attainment (all $P \leq 2.1 \times 10^{-4}$), whereas the EHR method factor and $R_{\mathrm{CF21}}$ were not (all $P \geq 0.32$). This mirrors the direct enrichment in frontal cortex BA9 (**Extended Data Fig. 4a**). Direct enrichment tests therefore cannot separate the two factors, and an apparently homogeneous enrichment of CF21 can index distinct mechanisms.

#### ***Supplementary Note 10: Brain enrichment with MR-effect covariates***

In the main analysis, we conditioned the partial Spearman correlation between a diagnosis’s $r_{\mathrm{g}}$ with each factor and its MAGMA enrichment on the diagnosis’s $r_{\mathrm{g}}$ with BMI and EA. Here we conditioned instead on the MR effects of BMI and EA on each diagnosis (**Supplementary Methods**). Across diagnoses, the MR effects ranked similarly to the matching genetic correlations (BMI $\rho = 0.90$ in FinnGen and 0.88 in MVP, EA $\rho = 0.89$ and 0.83) but explained less of the variance in factor $r_{\mathrm{g}}$ (**Supplementary Fig. 5e**).

For frontal cortex BA9, the partial correlation with the EHR method factor was similar under the two adjustments. It was $\rho = 0.48$ ($P = 1.9 \times 10^{-4}$) with $r_g$ covariates and $\rho = 0.49$ ($P = 1.3 \times 10^{-4}$) with MR covariates in FinnGen, and $\rho = 0.29$ ($P = 0.096$) and $\rho = 0.36$ ($P = 0.035$) in MVP (**Supplementary Fig. 5a–d**). BA9 enrichment remained unrelated to $R_{CF21}$ (FinnGen $\rho = 0.05$ and 0.22, MVP $\rho = 0.11$ and 0.15, all $P > 0.1$). For spinal cord excitatory neurons (Zeisel et al.), the association with the EHR method factor was also similar (FinnGen $\rho = 0.45$, $P = 5.2 \times 10^{-4}$, and $\rho = 0.42$, $P = 0.0014$, MVP $\rho = 0.46$, $P = 0.0057$, and $\rho = 0.44$, $P = 0.0090$).

Across the 238 cell types, partial correlations with the EHR method factor under the two covariate sets correlated at $r = 0.95$ in FinnGen and 0.93 in MVP (**Supplementary Fig. 5f,g**).

Conditioning on MR effects thus gave the same results for BA9 and spinal cord excitatory neurons, while removing less of the BMI- and EA-related variance. The $r_g$-adjusted estimates in the main text (**Fig. 4g,h**) are the more conservative of the two.

### Supplementary Figures

#### *Supplementary Fig. 1*

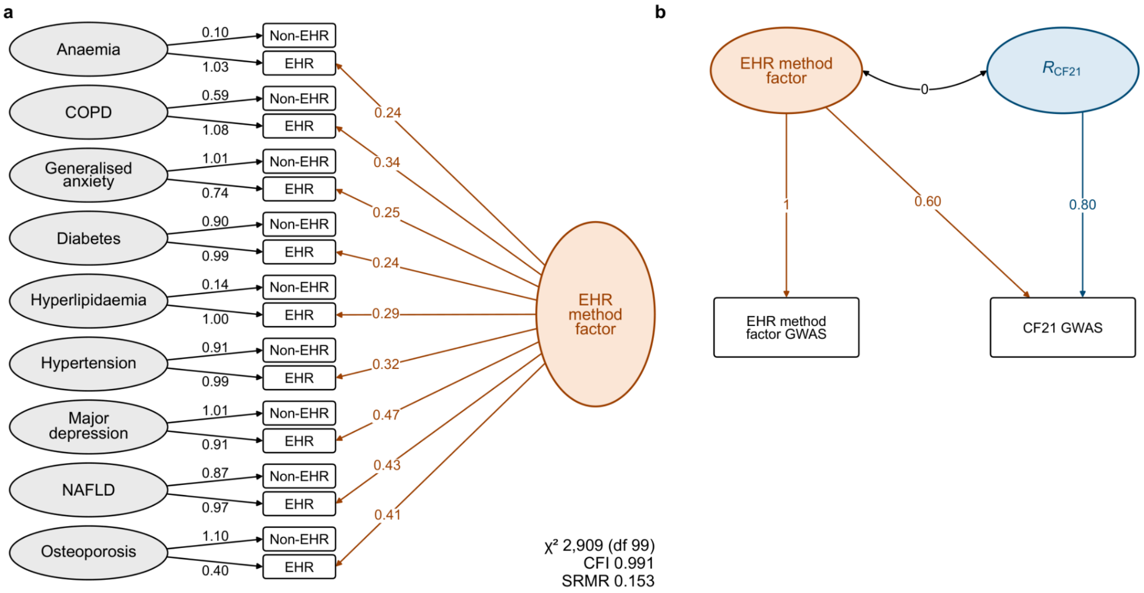



**Supplementary Fig. 1 | Structural models of the EHR method factor and of $R_{CF21}$. a**, Reference-indicator MTMM model. Each disease factor (grey) loads on the non-EHR and the EHR GWAS of its disease. The EHR method factor (orange) loads on the nine EHR GWAS only and is uncorrelated with the disease factors, which correlate freely (not drawn). Numbers are standardised loadings. Loadings are standardised to the observed genetic variance of each GWAS, so they can exceed 1 where the model implies more genetic variance than observed. Residual variances of the non-EHR GWAS are fixed to zero. Model fit is shown at bottom right. **b**, GWAS-by-subtraction of CF21. The EHR method factor and $R_{CF21}$ are uncorrelated. In the factor GWAS, each SNP is regressed on both factors (not drawn). Numbers are standardised loadings ($0.80 = \sqrt{(1 - 0.60^2)}$). The residual variances of both GWAS are fixed to zero.

### ***Supplementary Fig. 2***

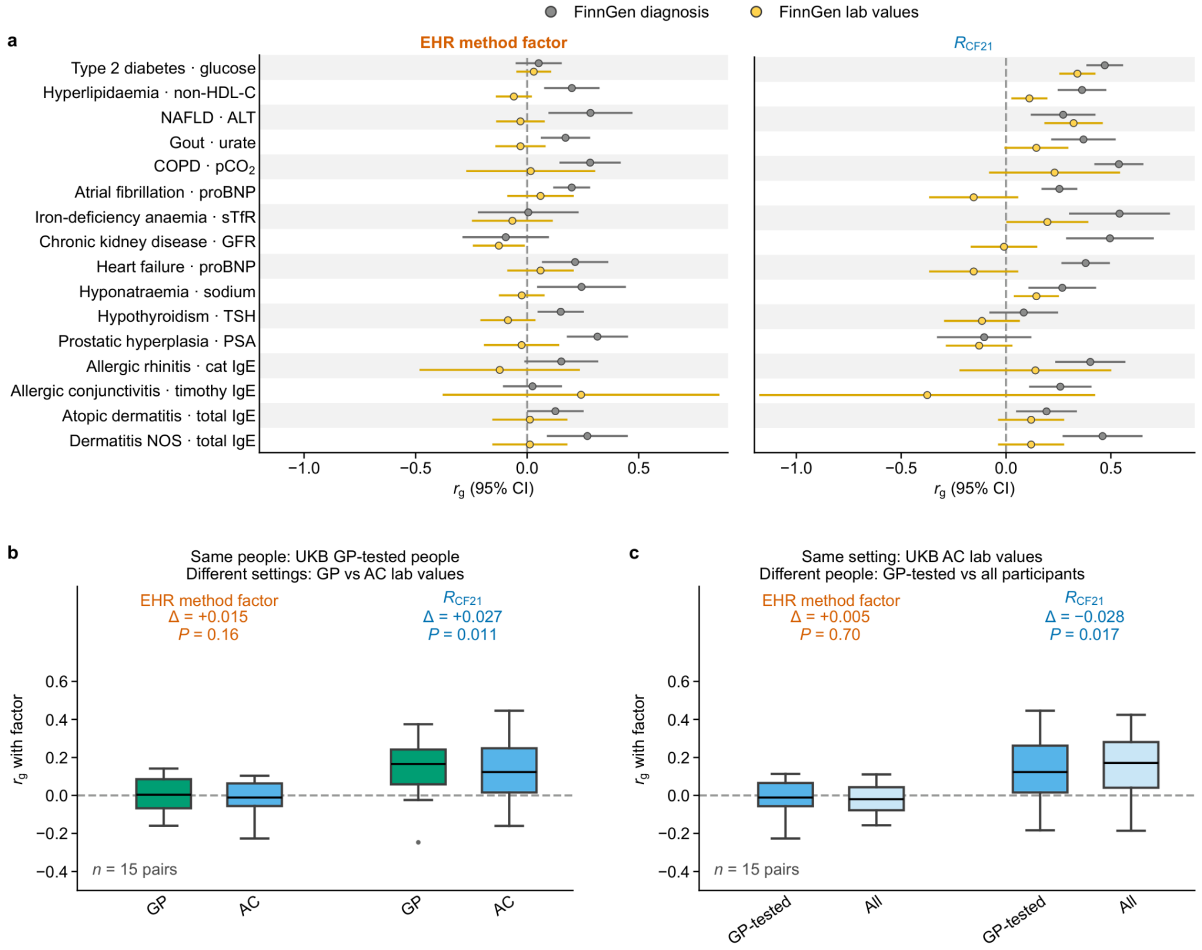


**Supplementary Fig. 2 | Paired diagnosis-versus-laboratory genetic correlations and tests of informed presence and selection bias across 15 UK Biobank laboratory values.** **a**, LDSC genetic correlations ($r_g$, 95% CI) with the EHR method factor (left) and $R_{CF21}$ (right) for each of the 16 aligned FinnGen diagnoses ($|r_g(\text{diagnosis, laboratory})| \geq 0.40$) and its matched Kanta quantitative laboratory measurement (14 distinct laboratory values, sign-aligned to disease risk). **b**, Informed-presence test across 15 UK Biobank laboratory values comparing GP-recorded measurements with assessment-centre (AC) measurements in the same GP-tested participants. **c**, Selection-bias test across the same 15 laboratory values comparing AC measurements in GP-tested participants with all European-ancestry UK Biobank participants (Pan-UKB). In **b–c**, box plots show the distribution of $r_g$ across the 15 laboratory values; inset $\Delta$ and two-sided $P$ values report fixed-effect pooled 200-block jackknife differences (full statistics in **Supplementary Note 3** and **Supplementary Table 4**).

### ***Supplementary Fig. 3***

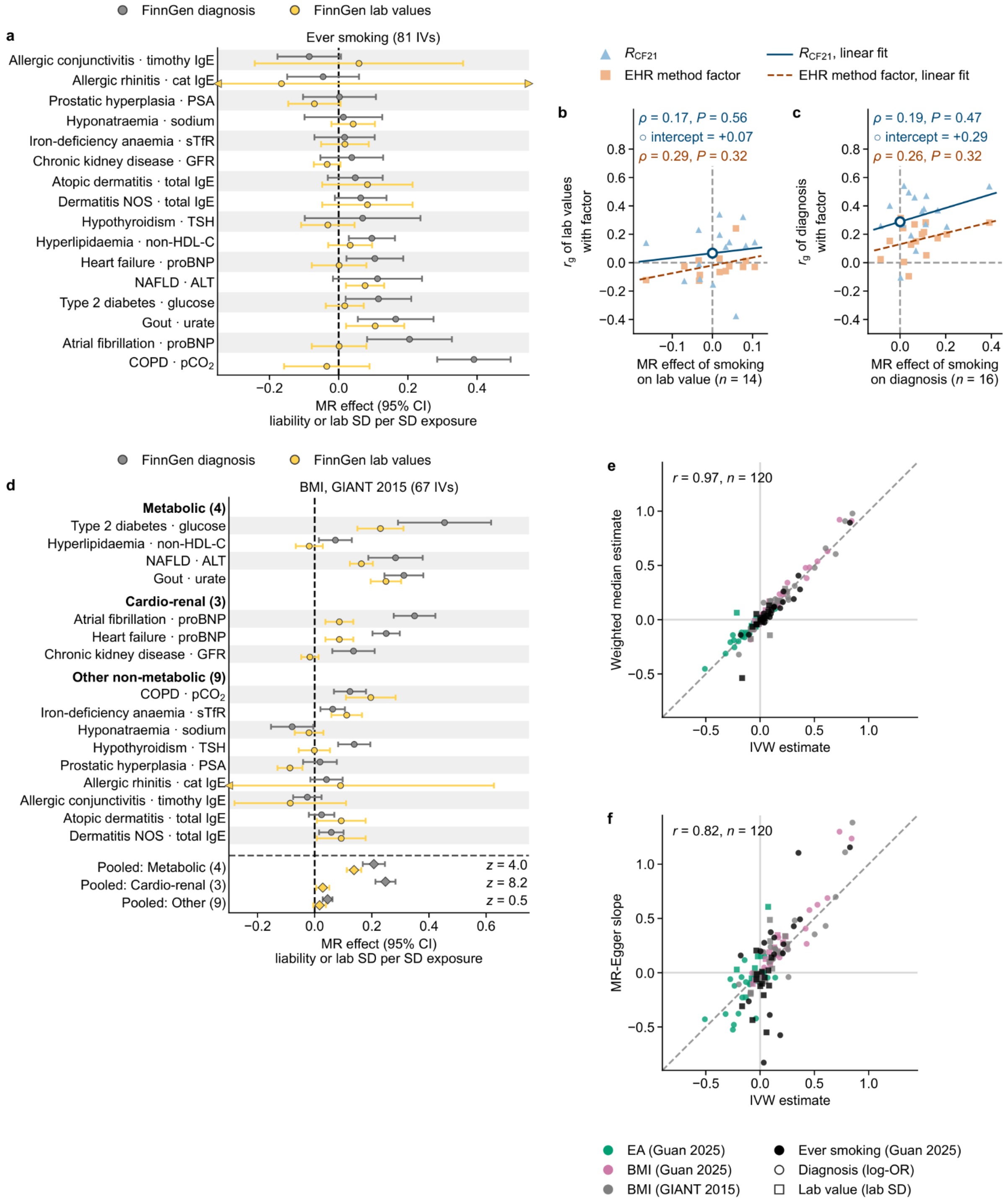



**Supplementary Fig. 3 | Ever-smoking Mendelian randomisation and sensitivity analyses. a**, Paired two-sample MR (multiplicative random-effects IVW; 81 instruments, mean $F = 43.1$) of ever smoking (Guan et al. 2025 population GWAS) on the 16 FinnGen diagnoses (liability scale) and their 14 distinct Kanta laboratory measurements (sign-aligned laboratory s.d.). **b**,**c**, Cross-outcome regressions of factor $r_g$ on ever-smoking IVW MR effect across the 14 distinct laboratory measurements (**b**; $R_{CF21}$ Spearman $\rho = 0.17$, $P = 0.56$, OLS intercept +0.07; EHR method factor $\rho = 0.29$, $P = 0.32$) and 16 diagnoses (**c**; $R_{CF21}$ $\rho = 0.19$, $P = 0.47$, intercept +0.29; EHR method factor $\rho = 0.26$, $P = 0.32$). Lines show OLS fits; open circles mark the $R_{CF21}$ intercept at zero MR effect. **d**, Paired IVW MR of UKB-independent GIANT 2015 BMI (67 instruments, mean $F = 67.5$). Diamonds indicate inverse-variance pooled effects by disease group (metabolic, $n = 4$; cardiorenal, $n = 3$; other, $n = 9$)

with $z$-statistics for the diagnosis-minus-laboratory difference. **e**,**f**, Agreement of multiplicative random-effects IVW with weighted median (**e**; Pearson $r = 0.97$) and MR-Egger slope (**f**; $r = 0.82$) across all 120 exposure–outcome estimates (EA, Guan BMI, GIANT BMI and ever smoking onto 16 diagnoses on the log-OR scale and 14 laboratory measurements in laboratory s.d.).

### ***Supplementary Fig. 4***

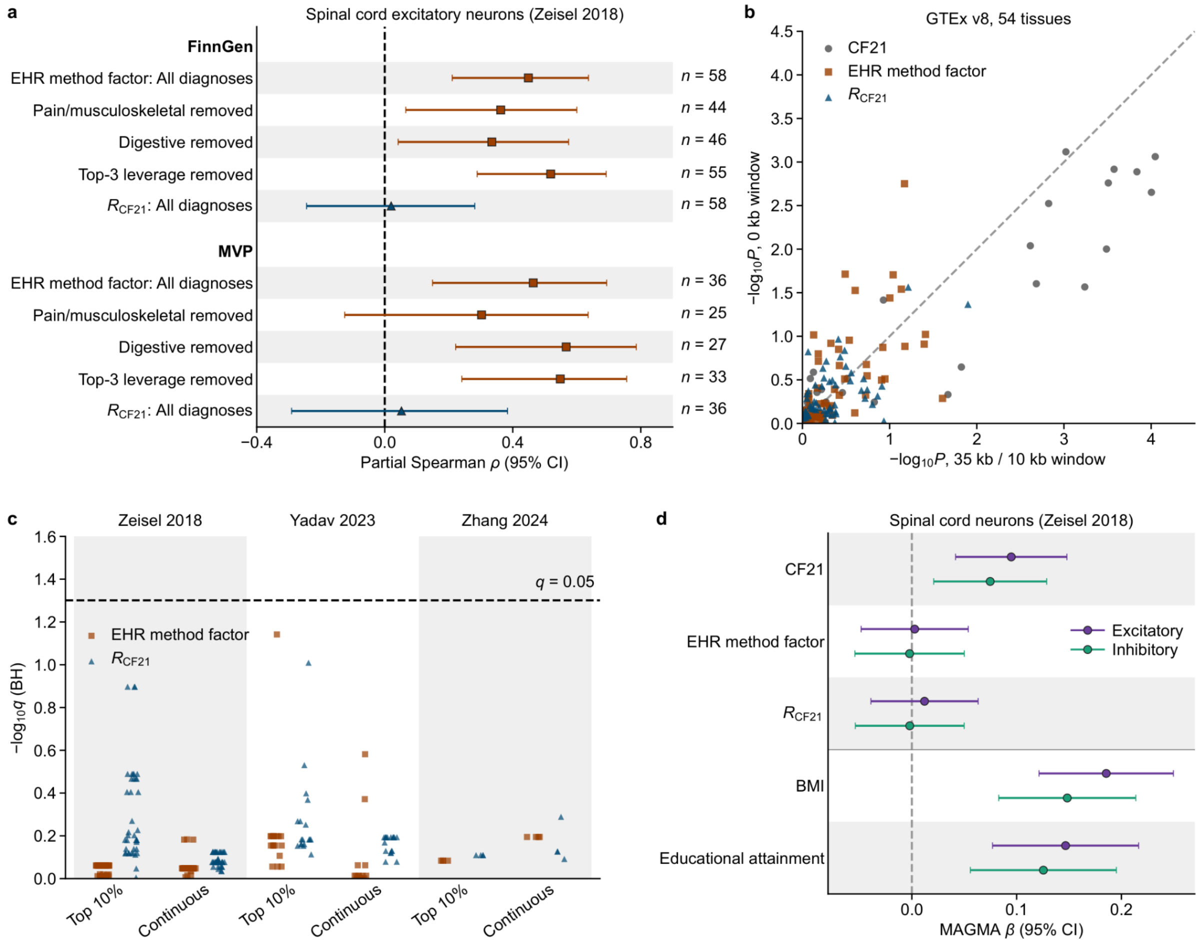



**Supplementary Fig. 4 | Sensitivity analyses for tissue and single-cell enrichment.** **a**, Partial Spearman $\rho$ (95% Fisher-$z$ CI, two-sided $P$, adjusted for LDSC $r_g$ with BMI and educational attainment) between diagnosis $r_g$ with EHR method factor and MAGMA top-10% enrichment for Zeisel et al. (2018) spinal cord excitatory neurons in FinnGen and MVP, comparing all diagnoses ($n = 58$, $\rho = 0.45$, $P = 5.2 \times 10^{-4}$; MVP $n = 36$, $\rho = 0.46$, $P = 0.0057$), after removing pain and musculoskeletal diagnoses (FinnGen $n = 44$, $\rho = 0.36$, $P = 0.018$; MVP $n = 25$, $\rho = 0.30$, $P = 0.16$), after removing digestive diagnoses (FinnGen $n = 46$, $\rho = 0.33$, $P = 0.026$; MVP $n = 27$, $\rho = 0.57$, $P = 0.0031$), and after removing the three highest-leverage diagnoses (FinnGen $n = 55$, $\rho = 0.52$, $P = 7.0 \times 10^{-5}$, excluding hypertension, colon cancer and type 2 diabetes; MVP $n = 33$, $\rho = 0.55$, $P = 0.0014$, excluding inguinal hernia, gastro-oesophageal reflux disease and type 2 diabetes), with $R_{CF21}$ across all diagnoses shown for reference (FinnGen $\rho = 0.02$, $P = 0.88$; MVP $\rho = 0.05$, $P = 0.77$). **b**, Direct MAGMA GTEx v8 tissue enrichment ($-\log_{10} P$, 54 tissues) comparing the primary 35-kb upstream / 10-kb downstream gene window against a 0-kb gene window for CF21, EHR method factor and $R_{CF21}$. **c**, Direct MAGMA single-cell enrichment ($-\log_{10}$ BH-FDR $q$) of EHR method factor and $R_{CF21}$ across three nervous-system atlases (Zeisel et al. 2018, 39 level-4 cell types; Yadav et al. 2023, 18 cell groups; Zhang et al. 2024, 4 neuron classes), evaluated by both top-10% gene sets and continuous specificity. Dashed line indicates $q = 0.05$; no category reaches significance for either factor (minimum $q = 0.072$ for EHR method factor and 0.098 for $R_{CF21}$, both in Yadav top-10% sets). **d**, Direct MAGMA enrichment ($\beta$, 95% CI = $\beta \pm 1.96$ SE) of CF21, EHR method factor, $R_{CF21}$, BMI and educational attainment in the Zeisel et al. (2018) spinal cord excitatory and inhibitory neuron top-10% gene sets (35-kb upstream / 10-kb downstream gene window).

### *Supplementary Fig. 5*

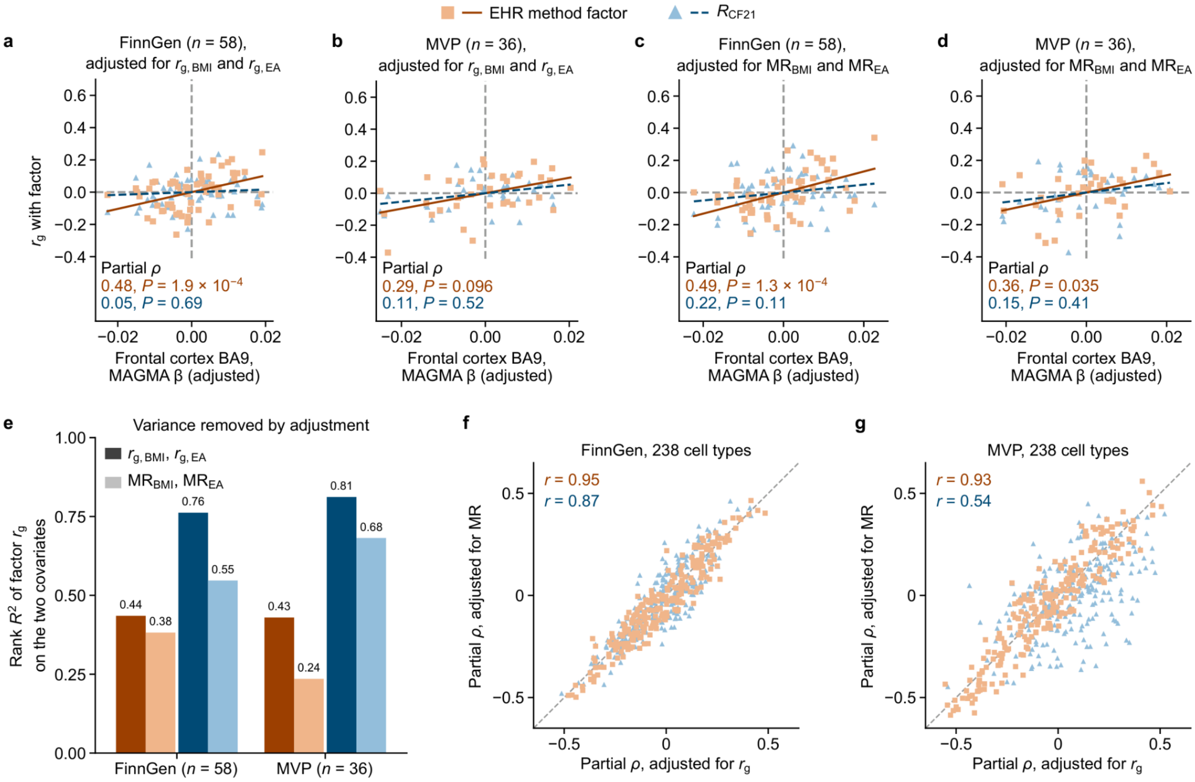


**Supplementary Fig. 5 | Brain enrichment adjusted for MR effects instead of genetic correlations.** **a–d**, $r_g$ of each diagnosis with the EHR method factor (squares, solid line) and $R_{CF21}$ (triangles, dashed line) against its frontal cortex BA9 MAGMA β. Both axes are residualised on $r_g$ with BMI and EA (**a**, FinnGen, $n$ = 58, **b**, MVP, $n$ = 36, as **Fig. 4g,h**), or on the IVW MR effects of BMI and EA (**c**, FinnGen, **d**, MVP). Partial Spearman ρ and $P$ are shown in each panel. **e**, Rank $R^2$ of each factor’s $r_g$ across diagnoses on the two covariates, $r_g$ with BMI and EA (dark bars) or MR effects (pale bars). **f,g**, Partial ρ of factor $r_g$ with the MAGMA β of each of 238 cell types, adjusted for $r_g$ ($x$ axis) or MR effects ($y$ axis), in FinnGen (**f**) and MVP (**g**). $r$ is the Pearson correlation across cell types. The dashed line is $y = x$.

### ***Supplementary Fig. 6***

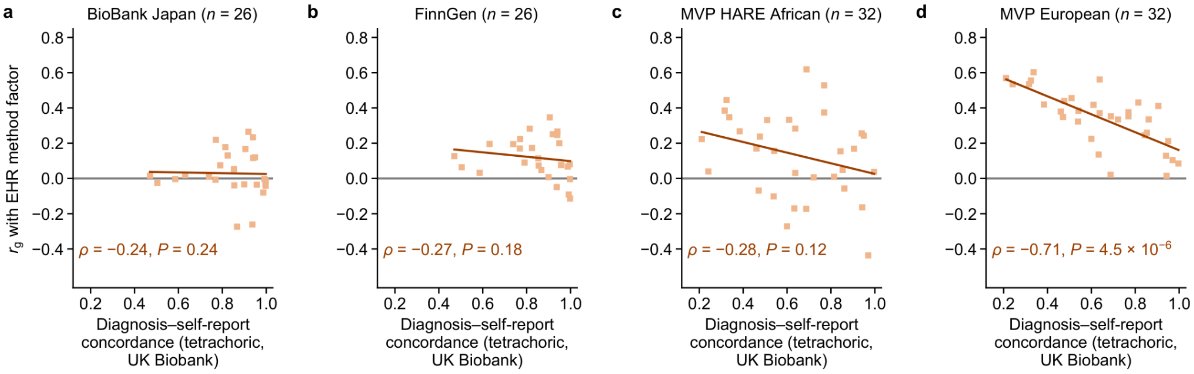



**Supplementary Fig. 6 | Cross-ancestry replication of the concordance gradient. a–d**, $r_g$ of each diagnosis with the EHR method factor against UK Biobank diagnosis–self-report concordance (tetrachoric correlation) in BioBank Japan (**a**, $n$ = 26), FinnGen for the same 26 diseases (**b**), the MVP HARE African ancestry group (**c**, $n$ = 32) and MVP European ancestry for the same 32 phecodes (**d**). Trans-ancestry $r_g$ (**a**, **c**) are Popcorn genetic-effect correlations with the European-derived factor. Lines show linear fits and inset values show Spearman $\rho$. All $P$ values are two-sided.

### Supplementary References


1. Dempster, E. R. & Lerner, I. M. HERITABILITY OF THRESHOLD CHARACTERS. *Genetics* **35**, 212–236 (1950).
2. Lee, S. H., Wray, N. R., Goddard, M. E. & Visscher, P. M. Estimating Missing Heritability for Disease from Genome-wide Association Studies. *Am. J. Hum. Genet.* **88**, 294–305 (2011).
3. Grotzinger, A. D. *et al.* Genomic structural equation modelling provides insights into the multivariate genetic architecture of complex traits. *Nat. Hum. Behav.* **3**, 513–525 (2019).
4. International HapMap 3 Consortium *et al.* Integrating common and rare genetic variation in diverse human populations. *Nature* **467**, 52–58 (2010).
5. Mallard, T. T. *et al.* Multivariate GWAS of psychiatric disorders and their cardinal symptoms reveal two dimensions of cross-cutting genetic liabilities. *Cell Genomics* **2**, 100140 (2022).
6. Lawrence, J. M. *et al.* Shared Genetic Liability across Systems of Psychiatric and Physical Illness. *Nat. Commun.* **17**, 2993 (2026).
7. Kuan, V. *et al.* A chronological map of 308 physical and mental health conditions from 4 million individuals in the English National Health Service. *Lancet Digit. Health* **1**, e63–e77 (2019).
8. Nab, L. *et al.* OpenSAFELY : A platform for analysing electronic health records designed for reproducible research. *Pharmacoepidemiol. Drug Saf.* **33**, e5815 (2024).
9. Chang, C. C. *et al.* Second-generation PLINK: rising to the challenge of larger and richer datasets. *GigaScience* **4**, 7 (2015).
10. Bryois, J. *et al.* Genetic identification of cell types underlying brain complex traits yields insights into the etiology of Parkinson’s disease. *Nat. Genet.* **52**, 482–493 (2020).
11. Zeisel, A. *et al.* Molecular Architecture of the Mouse Nervous System. *Cell* **174**, 999-1014.e22 (2018).
12. Yadav, A. *et al.* A cellular taxonomy of the adult human spinal cord. *Neuron* **111**, 328–344 (2023).
13. Zhang, D. *et al.* Spatial transcriptomics and single-nucleus RNA sequencing reveal a transcriptomic atlas of adult human spinal cord. *eLife* **12**, RP92046 (2024).
14. Rosseel, Y. **lavaan** : An *R* Package for Structural Equation Modeling. *J. Stat. Softw.* **48**, (2012).
15. Hemani, G. *et al.* The MR-Base platform supports systematic causal inference across the human phenome. *eLife* **7**, e34408 (2018).

16. Mounier, N. & Kutalik, Z. Bias correction for inverse variance weighting Mendelian randomization. *Genet. Epidemiol.* **47**, 314–331 (2023).
17. Adams, M. J. *et al.* Trans-ancestry genome-wide study of depression identifies 697 associations implicating cell types and pharmacotherapies. *Cell* **188**, 640-652.e9 (2025).
18. Grotzinger, A. D. *et al.* Genetic architecture of 11 major psychiatric disorders at biobehavioral, functional genomic and molecular genetic levels of analysis. *Nat. Genet.* **54**, 548–559 (2022).
19. Agniel, D., Kohane, I. S. & Weber, G. M. Biases in electronic health record data due to processes within the healthcare system: retrospective observational study. *BMJ* k1479 (2018) doi:10.1136/bmj.k1479.
20. Goldstein, B. A., Bhavsar, N. A., Phelan, M. & Pencina, M. J. Controlling for Informed Presence Bias Due to the Number of Health Encounters in an Electronic Health Record. *Am. J. Epidemiol.* **184**, 847–855 (2016).
21. Karczewski, K. J. *et al.* Pan-UK Biobank genome-wide association analyses enhance discovery and resolution of ancestry-enriched effects. *Nat. Genet.* **57**, 2408–2417 (2025).
22. Cai, N. *et al.* Minimal phenotyping yields genome-wide association signals of low specificity for major depression. *Nat. Genet.* **52**, 437–447 (2020).
23. Cai, N. *et al.* The predicament of heritable confounders. *Nat. Genet.* 1–7 (2026) doi:10.1038/s41588-025-02465-y.
24. Di, Y. & Cai, N. Learning lifetime disease liability reveals and removes genetic confounding in electronic health records. 2026.02.15.26346336 Preprint at https://doi.org/10.64898/2026.02.15.26346336 (2026).
25. The LifeLines Cohort Study *et al.* Genetic studies of body mass index yield new insights for obesity biology. *Nature* **518**, 197–206 (2015).
26. Guan, J. *et al.* Family-based genome-wide association study designs for increased power and robustness. *Nat. Genet.* **57**, 1044–1052 (2025).
27. Saunders, A. *et al.* Molecular Diversity and Specializations among the Cells of the Adult Mouse Brain. *Cell* **174**, 1015-1030.e16 (2018).
28. Lake, B. B. *et al.* Integrative single-cell analysis of transcriptional and epigenetic states in the human adult brain. *Nat. Biotechnol.* **36**, 70–80 (2018).

29. Major Depressive Disorder Working Group of the Psychiatric Genomics Consortium *et al.* Genetic identification of brain cell types underlying schizophrenia. *Nat. Genet.* **50**, 825–833 (2018).
30. Habib, N. *et al.* Massively parallel single-nucleus RNA-seq with DroNc-seq. *Nat. Methods* **14**, 955–958 (2017).
